# Automated Electroencephalography-Based Score of Neonatal Encephalopathy Severity

**DOI:** 10.64898/2026.12.29.26371665

**Authors:** Saeed Montazeri, Srinivas Kota, Sara Rapuc, Selena Das, Päivi Nevalainen, Marjo Metsäranta, Ela Chakkarapani, Lina F. Chalak, Sampsa Vanhatalo

**Author notes:** Drs Montazeri and Kota contributed equally. Corresponding Author: Saeed Montazeri, PhD.

## Abstract

**Importance:** Grading neonatal encephalopathy severity within hours of birth determines eligibility for therapeutic hypothermia, but early clinical examination is unreliable, and the electroencephalographic (EEG) background does not reliably separate mild from moderate encephalopathy.

**Objective:** To develop and externally validate a deep learning model estimating clinical encephalopathy severity from EEG.

**Design:** This multicenter diagnostic study used EEG recordings from prior clinical cohorts (2011-2025).

**Setting:** Neonatal intensive care units in Helsinki, Finland; Dallas, Texas; and Bristol, United Kingdom; external validation used a cloud platform that kept patient data at each site.

**Participants:** Neonates with perinatal asphyxia: 94 in the development cohort (Helsinki, 2016-2020) and 222 in 3 external validation cohorts.

**Exposure:** A convolutional neural network analyzed 20-minute single-channel EEG epochs plus postnatal age, yielding a continuous EEG-based Neonatal Encephalopathy Score (ENES; range, 0-3).

**Main Outcomes and Measures:** Separation of clinical Sarnat grades (perinatal asphyxia without encephalopathy and mild, moderate, and severe encephalopathy) at 4 to 6, 10 to 12, and 22 to 24 hours of age, benchmarked against the Brain State of the Newborn (BSN) index and amplitude-integrated EEG (aEEG); magnetic resonance imaging (MRI) injury and clinical outcome in 80 infants.

**Results:** Of 316 neonates, 147 (46.5%) were female. In cross-validation, ENES separated grades (ε², 0.65-0.71; *P* < .001), and accuracy for discrete grades rose from 62% at 6 hours to 71% at 24 hours (quadratic κ, 0.79-0.84). Externally, grade separation remained large (ε², 0.60-0.62 vs 0.37-0.59 for BSN and 0.21-0.36 for aEEG). ENES separated mild from moderate encephalopathy better than BSN (standardized difference, 1.62-1.90 vs 0.65-0.82; *P* ≤ .005), whereas BSN better separated moderate from severe encephalopathy. MRI correlations were similar for ENES and BSN (ρ, 0.58-0.61 vs 0.66-0.72; *P* ≥ .09), whereas BSN was more strongly associated with outcome.

**Conclusions and Relevance:** In this diagnostic study, ENES provided an automated, externally validated, temporally stable estimate of encephalopathy severity that best distinguished mild from moderate encephalopathy, the hypothermia threshold. Acute severity (ENES) and background recovery (BSN) appeared complementary; prospective evaluation is needed.

## Introduction

Early recognition and severity assessment of neonatal encephalopathy (NE) are critical for timely care decisions aiming to reduce the risk of long-term neurodevelopmental sequelae.^1^ Therapeutic hypothermia (TH) is started when an infant fulfills criteria for moderate or severe NE, necessitating recognition of NE severity during the first hours after birth. NE severity is currently assessed from clinical signs, which may be challenging to assess reliably during the earliest hours after birth.^2^ Therefore, international guidelines^3^ recommend supplementing clinical NE evaluation with scalp-recorded electroencephalography (EEG), reviewed with or without an amplitude-integrated EEG (aEEG) trend, which is now a well-established bedside aid for early stratification, therapeutic decision-making, and outcome prognostication.^1,4^

EEG-based NE assessment relies on the rationale that the initial level and early recovery of spontaneous electrocortical activity (background activity) reflect NE severity.^5,6^ However, there is a clinically significant gap: current EEG and aEEG approaches cannot support reliable recognition of mild NE. The well-known recovery of cortical activity from initial suppression to later continuous activity occurs only in infants with moderate to severe NE,^1,3^ whereas infants with mild NE show no initial suppression and therefore no recovery. Yet infants with mild NE are at significant developmental risk,^7,8^ and therapeutic trials are ongoing,^9,10^ prompting an urgent need for better early recognition of mild NE.^11,12^ Machine learning has enabled automated bedside assessment of neonatal brain monitoring data^13–16^ beyond conventionally assessed background patterns.^17^ For instance, a deep learning–based trend, Brain State of the Newborn (BSN), was developed^14^ and validated^18^ to visualize graded dynamics in EEG background activity. In NE severity assessment, however, background activity can be ambiguous: a discontinuous normal-voltage pattern may imply mild NE at very early postnatal hours, moderate NE by the end of the first postnatal day, or severe NE during later days.

In this study, we aimed to develop an objective, temporally stable index of NE severity for the first postnatal day. We developed the EEG-based Neonatal Encephalopathy Score (ENES), which can be displayed as a bedside trend, validated it using independent datasets from 3 international centers, benchmarked it against BSN and aEEG, and explored its association with neuroimaging and clinical outcomes.

## Methods

### Study Overview

The full study overview is presented in Figure 1. A total of 1906 hours of clinically indicated EEG monitoring data from 94 infants were used to develop the ENES algorithm, which provides a continuous index (range, 0-3) of NE severity from 20-minute epochs of single-channel EEG data. A convolutional neural network (CNN)^14^ was trained to predict the infants’ expert-defined Sarnat grades from the EEG data and the corresponding postnatal age (PNA) in hours. All infants had experienced perinatal asphyxia (PA) as the likely etiology of hypoxic-ischemic encephalopathy; hereafter, we use NE for hypoxic-ischemic encephalopathy.

**Figure 1.**
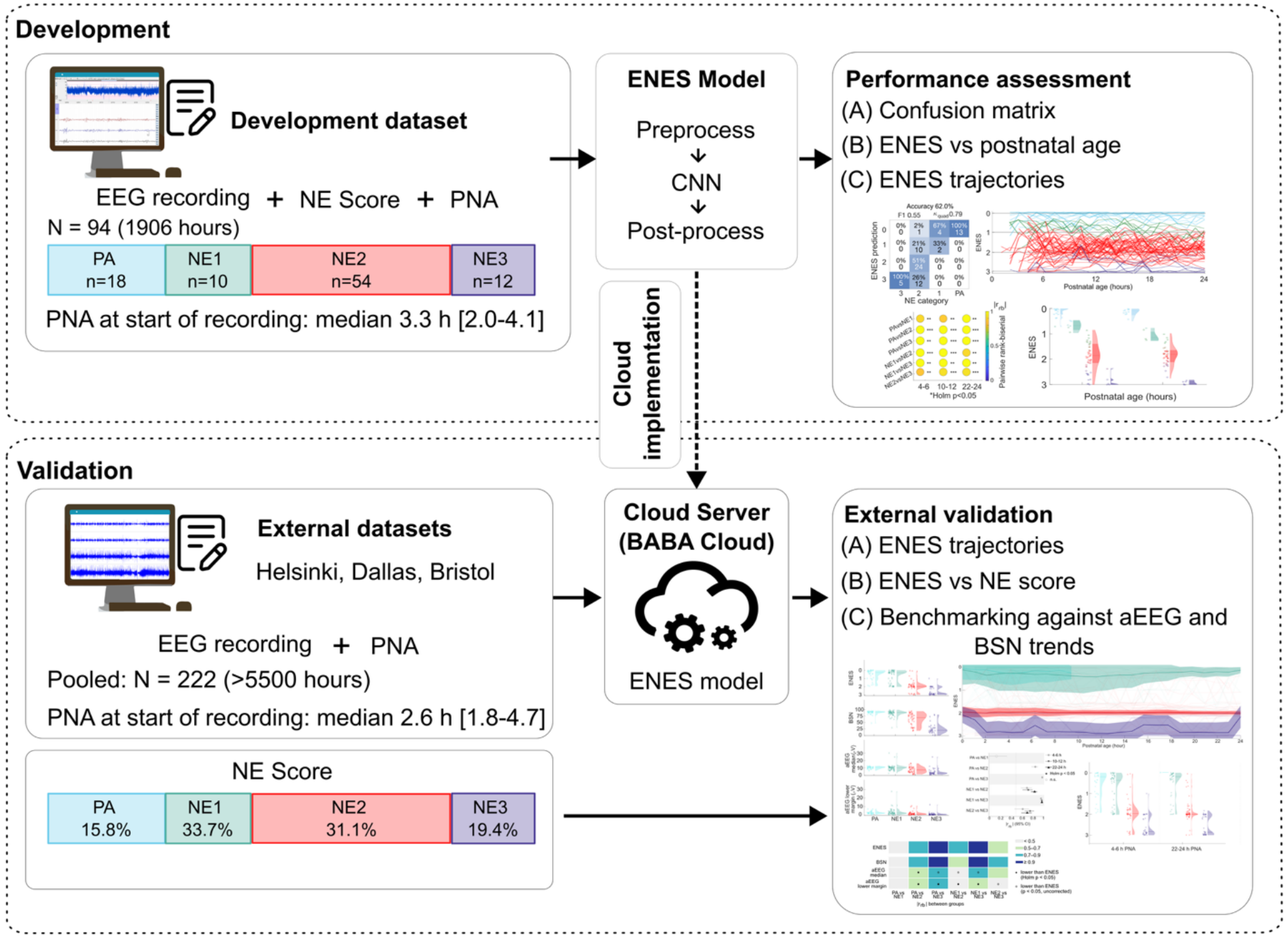
Study design. The ENES classifier was trained in the development dataset, and its performance was assessed from agreement between ENES and clinical NE grades, visual inspection of the ENES trends, and NE differentiation at different postnatal ages. For external validation by 3 clinical centers, the algorithm was implemented in the Babacloud platform. ENES-based differentiation of NE grades was assessed visually from the trends and statistically from ENES levels in different postnatal time windows, and compared with the aEEG and BSN trends. ENES was further evaluated against neuroimaging and clinical outcomes available in the Helsinki cohort. aEEG indicates amplitude-integrated EEG; BSN, Brain State of the Newborn; CNN, convolutional neural network; ENES, EEG-based Neonatal Encephalopathy Score; NE, neonatal encephalopathy (NE1, mild; NE2, moderate; NE3, severe); PA, perinatal asphyxia without NE; PNA, postnatal age.

The ENES algorithm was validated against clinical NE severity using 3 independent datasets from Helsinki, Finland; Dallas, Texas; and Bristol, United Kingdom (Figure 1). This study was not registered because it is a methods development that uses datasets collated from prior clinical studies. The development and Helsinki validation datasets were collected with approval from the Ethics Committee of Helsinki University Hospital, the Dallas dataset with approval from the UT Southwestern Medical Center Institutional Review Board, and the Bristol dataset with approval from the East Midlands–Nottingham 1 Research Ethics Committee. The requirement for consent for retrospective use of deidentified data was waived by the committees. Only deidentified EEG files were processed on the Babacloud platform, and only nonidentifiable algorithm outputs were shared between centers. Sex was determined and recorded by the treating clinician and recorded in the medical records. Race and ethnicity are not reported, because they were not collected in all source cohorts due to being considered not essential information in the respective study contexts.

### Development Dataset

The development dataset consisted of 94 full-term neonates with clinical signs of perinatal asphyxia, sourced from two previously published cohorts ^14,19^. An expert neonatologist (MM) conducted a uniform clinical NE classification based on medical records, using the most severe assessment during the first day, and grouped the infants into four NE severity categories: perinatal asphyxia without NE (PA, n=18), mild NE (NE1, n=10), moderate NE (NE2, n=54), and severe NE (NE3, n=12). The EEG recordings began within the first 4–6 hours of life for most infants.

### External Validation datasets

Three independent datasets (DS #1-3) were used for external validation, collected from three were collected from 3 different medical environments, using 3 different, widely used EEG systems. The datasets comprised 222 infants, all born at 36 weeks’ gestation or later, with PA and clinical indications for NE assessment by the modified Sarnat method (eTable 1 in Supplement 1). In the Bristol dataset, moderate and severe NE were recorded as a combined category and analyzed as NE3.

### EEG Preprocessing

EEG recordings were preprocessed identically for all datasets, and each EEG channel was processed independently to allow any channel configuration. A bandpass filter (0.5-32 Hz) and a notch filter to remove power-line noise were applied. Signals were then resampled to 64 Hz and segmented into 20-minute epochs with 10-minute overlap. Epoch amplitudes were clipped to ±250 µV and scaled. No explicit artifact detection or epoch rejection was performed. Instead, amplitude clipping limits the influence of high-amplitude transients, and averaging NE probabilities across channels limits the impact of artifacts in single or few channels.

### Development of the ENES Classifier

The CNN (eFigure 1 in Supplement 1) used 2 inputs: a 20-minute single-channel EEG segment and the infant’s postnatal age rounded to the nearest hour. The architecture and training procedure were adapted from a previous study in a comparable infant population^14^ (eMethods in Supplement 1).

The model outputs probability distributions for the 4 NE severity categories in each channel for each 20-minute EEG epoch (length optimized empirically; eTable 2 in Supplement 1). These were averaged across channels and then converted into a continuous score as the probability-weighted mean of the grade values (PA = 0 to severe = 3), ie, ENES = Σ k·p_k_. The score was smoothed using a moving average filter with a 3-epoch window (40 minutes).

### External Validation via Computational Cloud

The ENES pipeline was deployed into Babacloud, a cloud analysis platform^20–22^ that allows geographically distributed analyses without sharing sensitive patient data. Its outputs are nonidentifiable and could be collated across centers. The Babacloud implementation was validated against the original ENES implementation using the 1906 hours of development data (Pearson *r* = 1.000; maximum absolute difference, 0). Each site also used Babacloud to compute BSN for its own EEG recordings. The aEEG trends were computed locally using a MATLAB script shared across all participating centers.

### Benchmarking Against BSN and aEEG

ENES performance was compared with 2 existing computational approaches: (1) BSN, a previously validated deep learning measure of EEG background activity,^14^ and (2) the median amplitude and lower margin of the aEEG trend. We used per-patient median levels of each measure within 3 postnatal time windows (4-6, 10-12, and 22-24 hours).

### MRI and Clinical Outcomes

MRI and outcome analyses included all 80 infants in the Helsinki datasets with available MRI and clinical outcome data.^19^ MRI was graded on a 6-level ordinal scale from normal to cerebral hemispheric devastation, and clinical outcomes included normal, cerebral palsy with or without epilepsy, and death (eMethods in Supplement 1).

### Statistical Analysis

Classifier performance was estimated first by leave-one-subject-out (LOSO) cross-validation within the full development dataset at 6, 12, and 24 hours postnatal age using confusion matrices, accuracy, unweighted F1 score, and Cohen κ with quadratic weights; 95% CIs were obtained by bootstrapping with 2000 resamples. Spearman rank correlations were used between per-patient EEG-based values and MRI scores, and they were compared using the Pearson and Filon *z* test for dependent overlapping correlations (cocor).

Per-patient medians per time window were compared with nonparametric statistics because of nonnormal distributions and relatively low sample sizes. Within each time window, a Kruskal-Wallis test evaluated whether distributions differed across NE grades, with the ε² effect size (≥0.26, large). When the omnibus test was significant, all pairwise contrasts were examined with Wilcoxon rank-sum tests, with *P* values adjusted within each time window using the Holm procedure. Effect size was assessed with the rank-biserial correlation (*r*_rb_; 95% CI).

Additionally, we accounted for the dependence between time windows within individuals using linear mixed-effects models with a random intercept per infant. Pairwise contrasts were expressed as standardized differences, and ENES and the other EEG-based measures were modeled jointly to compare their grade separation within infants (eMethods in Supplement 1). Analyses used MATLAB, version 2024b (MathWorks). Tests with *P* < .05 considered significant.

## Results

Of the 316 infants, 147 (46.5%) were female (eTable 1 in Supplement 1). Median PNA at the start of recording was 3.3 hours (IQR, 2.0-4.1 hours) in the development dataset and 2.6 hours (IQR, 1.8-4.7 hours) in the validation datasets.

### ENES Performance in Cross-Validation

There was good overall agreement between discrete ENES grades and clinical NE severities (Figure 2A), with accuracy improving from 62% at 6 hours PNA (unweighted F1 score, 0.55; κ, 0.79) to 68% at 12 hours and 71% at 24 hours (κ, 0.84 at both). Very few prediction errors spanned more than 1 NE severity grade; for instance, infants with NE3 were never classified as PA or NE1.

**Figure 2.**
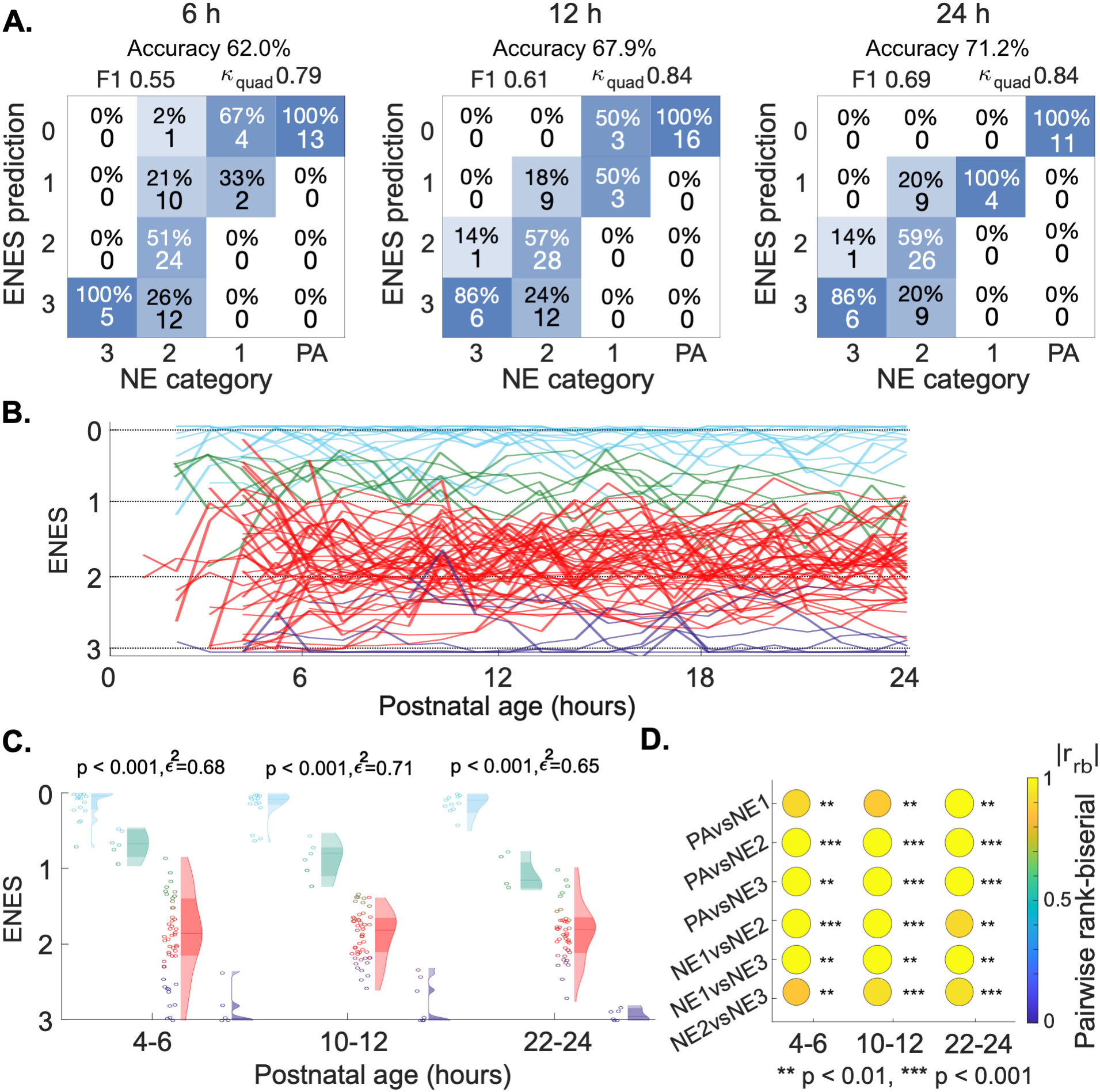
ENES Performance in the Development Dataset. A, Confusion matrices at 6, 12, and 24 hours of postnatal age, with accuracy, quadratically weighted κ, and unweighted F1 score. B, Individual ENES trends under leave-one-subject-out cross-validation for the first 24 postnatal hours, colored by clinical neonatal encephalopathy (NE) grade (blue, perinatal asphyxia [PA] without NE; green, mild NE [NE1]; red, moderate NE [NE2]; purple, severe NE [NE3]). C, Per-infant median ENES values in 3 postnatal time windows, with Kruskal-Wallis ε^2^ and *P* value above each window. D, Pairwise rank-biserial |*r*_rb_| between grades (\**P* < .05, \*\**P* < .01, \*\*\**P* < .001; Holm corrected). ENES indicates EEG-based Neonatal Encephalopathy Score.

Continuous ENES values yielded trends with robust differentiation of all NE grades from the earliest hours of life (Figure 2B). The ENES stayed near the level of each grade, from about 0 in PA to about 3 in NE3.

Median ENES levels differed between NE severity grades in all 3 postnatal time windows (Kruskal-Wallis, all *P* < .001; ε² = 0.68 at 4-6 hours, 0.71 at 10-12 hours, and 0.65 at 22-24 hours). Pairwise tests confirmed significant separation between all grades, including PA vs NE1 (|*r*_rb_| = 0.88-1.00) (Figure 2C and D).

### External Validation of ENES

ENES was then externally validated using 3 independent datasets (n = 222). Pooled (Figure 3) and per-site results (eResults and eFigures 3-5 in Supplement 1) show that ENES trends remained close to the level of each clinical NE category. ENES differed between NE grades in each postnatal time window (*P* < .001; ε² = 0.60-0.62), and pairwise comparisons involving NE2 or NE3 were significant (|*r*_rb_| = 0.62-0.99), including NE1 vs NE2 (|*r*_rb_| = 0.70-0.84); however, PA and NE1 were not significantly differentiated (|*r*_rb_| = 0.14 at 4-6 hours). These results support generalizability of ENES across EEG systems, clinical settings, and geographic locations.

**Figure 3.**
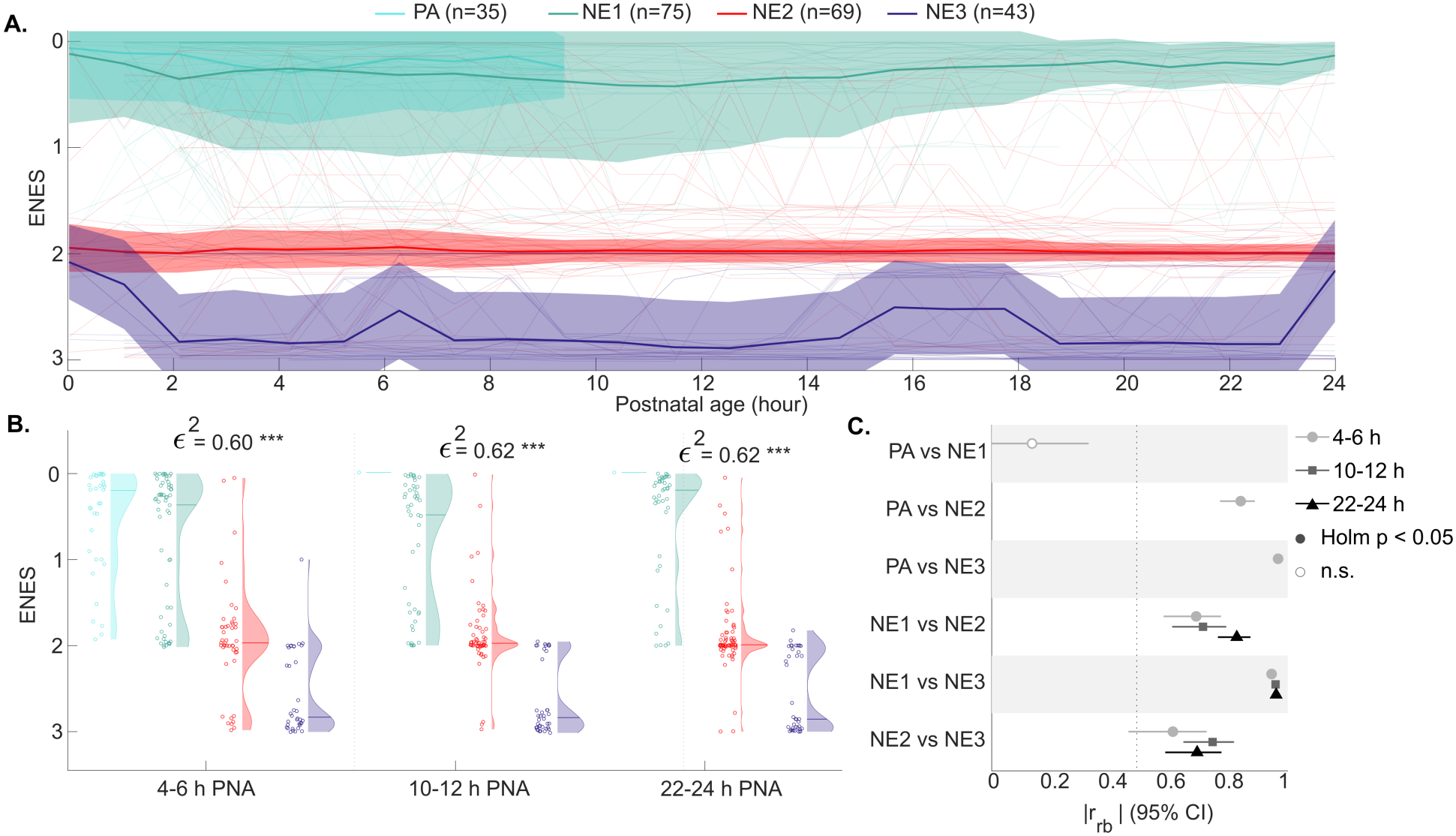
External Validation of ENES Pooled Across the 3 Validation Datasets. A, ENES trends for each infant (thin lines), with the median (thick line) and IQR (shaded) for each neonatal encephalopathy (NE) grade. B, Per-infant median ENES values in 3 postnatal time windows, with Kruskal-Wallis ε². C, Pairwise effect sizes (|*r*_rb_| with 95% CI); filled markers indicate Holm-corrected *P* < .05, and open markers, not significant. Blue indicates perinatal asphyxia (PA) without NE; green, mild NE (NE1); red, moderate NE (NE2); and purple, severe NE (NE3). ENES indicates EEG-based Neonatal Encephalopathy Score; PNA, postnatal age.

### Benchmarking ENES With BSN and aEEG

In the validation cohorts, ENES showed the largest effect size in group comparisons across all time windows (ε² = 0.60-0.62) (Figure 4A; eTable 3 in Supplement 1). The effect size with BSN was nearly identical at 4-6 hours (ε² = 0.59), dropping at later time windows (ε² = 0.37 and 0.42), whereas both aEEG measures yielded clearly lower effect sizes (median amplitude, 0.30-0.36; lower margin, 0.21-0.26). In pairwise comparisons (Figure 4B; eFigure 6 in Supplement 1), ENES gave the largest separation between NE1 and NE2 in every time window (|*r*_rb_| = 0.70, 0.73, and 0.84 vs 0.65, 0.47, and 0.40 for BSN). In cohort-adjusted mixed-effects models, ENES separated NE1 from NE2 better than BSN within the same infants in every window (difference, 0.51-0.78 SD; all *P* ≤ .005), whereas BSN separated NE2 from NE3 better than ENES (standardized difference, 1.93-2.05 vs 0.82-1.00) (eResults and eFigure 7 in Supplement 1). NE grade explained a similar proportion of variance in ENES and BSN (marginal *R*², 0.41 and 0.40) and less in aEEG (0.19 and 0.07), with no significant change across windows (all *P* ≥ .53).

**Figure 4.**
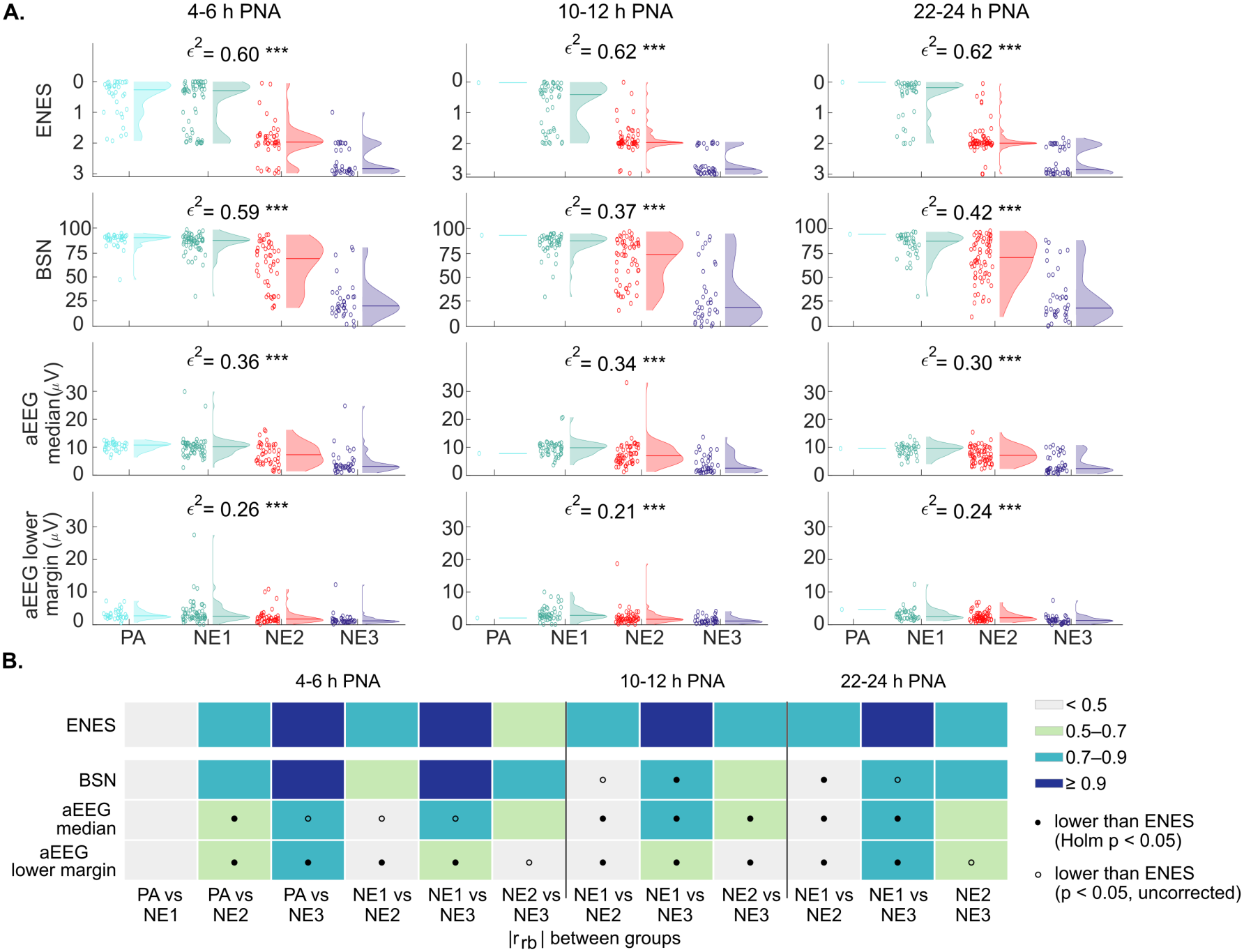
Benchmarking ENES Against BSN and aEEG in Differentiating NE Severity. A, Per-infant median values of each measure by clinical grade in 3 postnatal time windows, with Kruskal-Wallis ε² above each panel. B, Pairwise effect sizes (|*r*_rb_|) for each pair of grades, shown as color bands; filled circles indicate lower than ENES at Holm-corrected *P* < .05, and open circles, lower than ENES at uncorrected *P* < .05. aEEG indicates amplitude-integrated EEG; BSN, Brain State of the Newborn; ENES, EEG-based Neonatal Encephalopathy Score; NE, neonatal encephalopathy (NE1, mild; NE2, moderate; NE3, severe); PA, perinatal asphyxia without NE; PNA, postnatal age.

**Figure 5.**
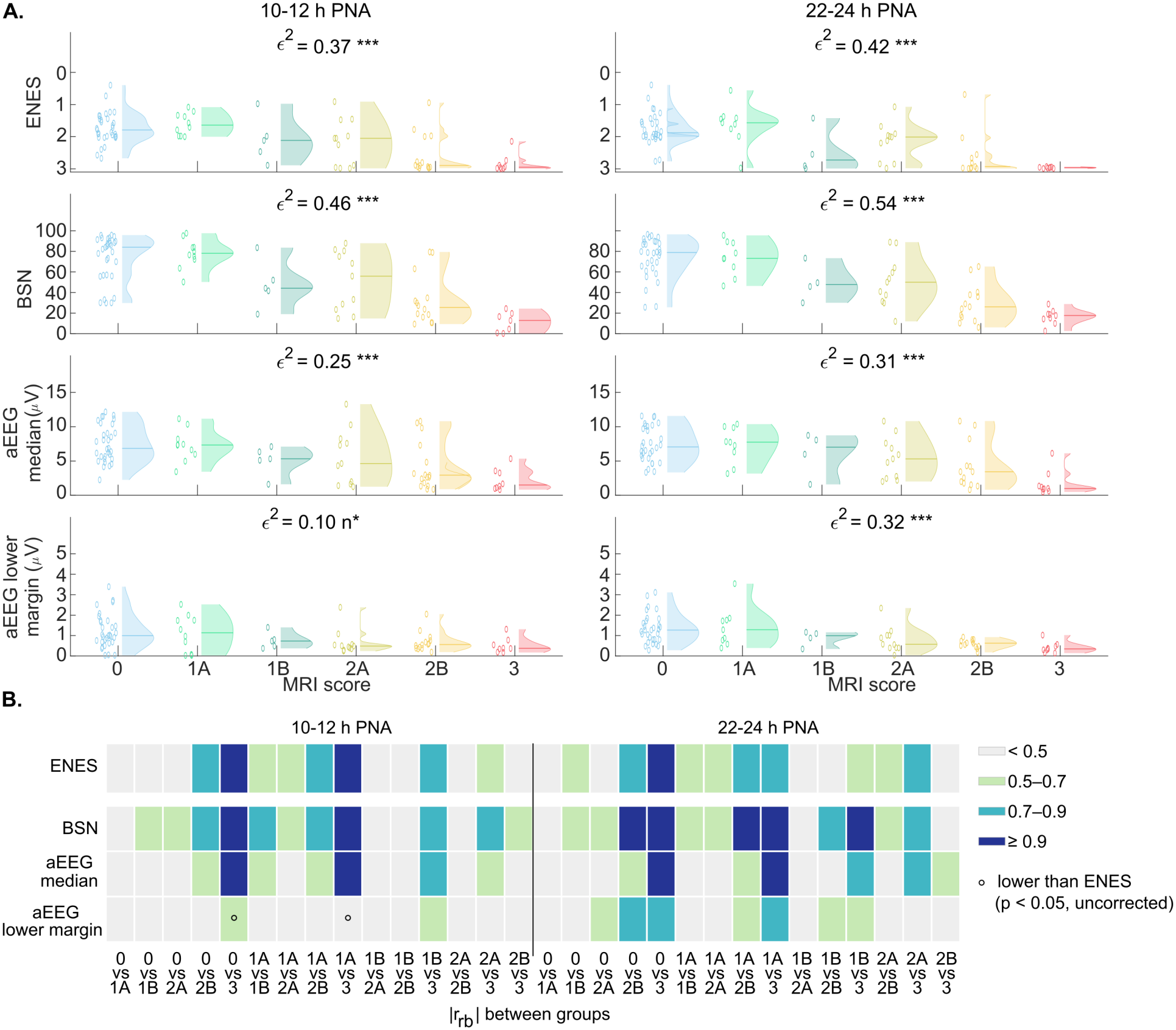
Differentiation of MRI Scores by ENES, BSN, and aEEG. A, Per-infant values by MRI score in 2 postnatal time windows, with Kruskal-Wallis ε² above each panel. B, Pairwise effect sizes (|*r*_rb_|) between MRI scores, shown as color bands; open circles indicate lower than ENES at uncorrected *P* < .05. aEEG indicates amplitude-integrated EEG; BSN, Brain State of the Newborn; ENES, EEG-based Neonatal Encephalopathy Score; MRI, magnetic resonance imaging; PNA, postnatal age.

### Benchmarking ENES With BSN and aEEG in Predicting Outcomes

#### MRI Injury

ENES and the other EEG measures differed significantly across MRI scores in both time windows (Figure 4; eFigure 8A in Supplement 1), whereas clinical NE severity was only partly related to the degree of MRI injury (eFigure 9 in Supplement 1). The largest effect sizes were observed with BSN (ε² = 0.46 and 0.54 at 10-12 and 22-24 hours, respectively), followed by ENES (0.37 and 0.42) and aEEG (median amplitude, 0.25 and 0.31; lower margin, 0.10 and 0.32).

Per-patient correlations with MRI score were significant (*P* < .001) for all measures in both windows (ρ at 10-12 and 22-24 hours, respectively: ENES, 0.58 and 0.61; BSN, 0.66 and 0.72; aEEG median amplitude, 0.51 and 0.55; aEEG lower margin, 0.38 and 0.59). The difference between ENES and BSN was not significant (10-12 hours: *z* = -1.45; *P* = .15; 22-24 hours: *z* = -1.68; *P* = .09). ENES correlated more strongly than aEEG lower margin at 10-12 hours (*z* = 2.11Taken together, ENES provides predictive value for MRI injuries at levels that are statistically comparable to BSN, and comparable to or stronger than aEEG.

#### Clinical Outcome

Levels of ENES, BSN, and aEEG median amplitude differed significantly between clinical outcome groups in both time windows (eFigure 2). At 10-12 hours, BSN showed the largest separation (ε² = 0.42), followed by ENES (0.31) and aEEG median amplitude (0.24); aEEG lower margin did not differ (ε² = 0.06; *P* = .06). At 22-24 hours, outcome separation was stronger for all measures (BSN, 0.54; aEEG median amplitude, 0.41; ENES, 0.39; aEEG lower margin, 0.27; all *P* < .001).

At 22-24 hours, all EEG measures separated extreme outcomes, but only BSN provided significant separation within adverse outcomes (eTables 5-7 in Supplement 1).

## Discussion

This study introduces and externally validates ENES, a deep learning–based trend measure of NE severity after perinatal asphyxia, using 20-minute epochs of single-channel EEG data. ENES achieved robust and stable separation across the NE spectrum from mild to severe, and the results generalized across EEG systems, clinical settings, and geographic locations. The findings are in line with prior research showing that automated grading of newborn EEG can provide an objective assessment of background activity,^13,20,22,23^ while more nuanced signal aspects may disclose clinically useful information at the milder end of the NE spectrum.^24,25^ The clearest advance over existing EEG trends is seen at the mild-moderate boundary, where current NE assessment methods are weakest and the therapeutic implications are strongest. Generalizability was established using a cloud-based deployment platform without data sharing, providing a practical example toward scalable, standardized neonatal neuromonitoring, first in clinical trials and then in bedside routine.

ENES has 2 key conceptual contributions. First, it explicitly encodes postnatal age alongside the EEG signal. Instead of using background activity as a time-variant NE surrogate, ENES learns EEG characteristics that directly link to clinical NE severity, which likely explains its superior performance at the mild-to-moderate boundary. The ability to separate mild from moderate NE is arguably its most clinically important feature because this boundary commonly defines eligibility for TH or other neuroprotective therapies.^9,26^ Second, its output provides a graded value of NE severity rather than discrete categories. It is now well acknowledged^27^ that NE represents a spectrum of conditions rather than the discrete categories of current subjective scores, posing major bedside challenges at the category boundaries.^28^ Considering the overlapping developmental courses in mild and moderate NE, a more granular assessment of NE severity and its temporal fluctuation could support earlier and more individualized therapeutic decisions, including enrollment in trials of adjunctive neuroprotective agents.

ENES correlated with MRI injury at a level comparable to BSN and aEEG median amplitude, whereas BSN outperformed ENES in separating clinical outcomes. While these findings were partly expected from the known relationships between NE severity and later outcomes,^20,29^ the differences between ENES and BSN underscore their complementary clinical utility: early therapeutic decisions based on acute NE severity could gain from ENES, whereas later neurodevelopmental prognostication could benefit more from the electrocortical recovery measured by BSN.

## Limitations

This study has limitations. First, the training target, clinical NE severity, was assessed by experienced clinicians, but we do not have independent measures of their mutual reliability. This ambiguity is highest with PA vs NE1,^30^ causing residual label noise that directly deflates ENES performance. ENES separated PA from NE1 in the development cohort but not in the pooled validation cohorts, which could be partly due to latent inter-site differences in clinical assessment at the NE category boundaries. Future multisite work could use ENES as an objective benchmark to explore possible differences between sites. Second, a single clinical NE grade was used to train ENES over all 24 postnatal hours, although NE severity may fluctuate over time. Training of the model with repeated clinical NE assessments could yield higher accuracy. Third, underrepresentation of PA and NE1 in all available retrospective cohorts compromises both training and validation performance, and future cohorts emphasizing these categories could improve ENES performance. Fourth, ENES was trained and validated on recordings from 3 large international sites with 3 widely used EEG systems, yet a wider range of sites and EEG systems will be essential to document its generalizability. Fifth, our MRI and outcome analyses should be considered proof of concept only, and prospective studies are essential for establishing the clinical implications of ENES and its comparative value against existing EEG trends and other bedside information.

## Conclusions

In this diagnostic study, ENES provided an automated, temporally stable, and externally validated assessment of NE severity as a bedside trend, which separated mild from moderate NE better than existing EEG trends. Graded NE severity assessment with high temporal resolution provides an opportunity to carry out clinical studies that consider NE a spectrum of brain conditions with objectively trackable, dynamic clinical courses. Deployment via the cloud platform enables geographically distributed studies without legally complex data sharing. Future work should focus on prospective multisite studies, integration with clinical decision pathways, and investigation of ENES in combination with BSN for enhanced outcome prediction.

## Data Availability

Deidentified, per-infant derived data underlying the results (ENES, BSN, and aEEG values per time window, clinical grade, MRI score, and outcome category) will be available to researchers who provide a methodologically sound proposal, subject to approval by the ethics committees of the contributing centers and a data access agreement. Requests should be sent to the lead investigator at each center (S.V., E.C., L.F.C.). Raw EEG recordings cannot be shared because of national data protection regulations. The ENES algorithm is available for research use through the Babacloud platform (credentials from S.M. or S.V.).

## Author Contributions

Dr Montazeri (Helsinki) had full access to all the data in the study and take responsibility for the integrity of the data and the accuracy of the data analysis.

*Concept and design:* Montazeri, Vanhatalo.

*Acquisition, analysis, or interpretation of data:* All authors.

*Drafting of the manuscript:* Montazeri, Vanhatalo.

*Critical review of the manuscript for important intellectual content:* All authors.

*Statistical analysis:* Montazeri.

*Obtained funding:* Vanhatalo, Chalak, Chakkarapani

*Administrative, technical, or material support:* Montazeri, Kota, Rapuc, Das, Nevalainen, Metsäranta.

*Supervision:* Chakkarapani, Chalak, Vanhatalo.

## Additional Contributions

We thank the families who took part in the original cohort studies and the clinical and EEG staff at Helsinki University Hospital, Parkland Hospital (Dallas), and St Michael’s Hospital (Bristol).

## Use of Artificial Intelligence

During the preparation of this work the authors used Claude (Opus 5.5, Anthropic 10-12/2026) to aid in drafting specific components of the text and to verify language or other consistency. The authors fully reviewed and edited the content and take full responsibility for the content of the publication.

## References

1. Chalak L, Hellstrom-Westas L, Bonifacio S, et al. Bedside and laboratory neuromonitoring in neonatal encephalopathy. Semin Fetal Neonatal Med. 2021;26(5):101273.

2. British Association of Perinatal Medicine. Therapeutic hypothermia for neonatal encephalopathy: a BAPM framework for practice. British Association of Perinatal Medicine; December 2020. Updated March 20, 2025. https://www.bapm.org/resources/237-therapeutic-hypothermia-for-neonatal-encephalopathy

3. Dilena R, Raviglione F, Cantalupo G, et al. Consensus protocol for EEG and amplitude-integrated EEG assessment and monitoring in neonates. Clin Neurophysiol. 2021;132(4):886–903.

4. El-Dib M, Abend NS, Austin T, et al. Neuromonitoring in neonatal critical care part I: neonatal encephalopathy and neonates with possible seizures. Pediatr Res. 2023;94(1):64–73.

5. El-Dib M, Abend NS, Austin T, et al. Neuromonitoring in neonatal critical care part II: extremely premature infants and critically ill neonates. Pediatr Res. 2023;94(1):55–63.

6. Hellström-Westas L, de Vries LS, Vanhatalo S, eds. An Atlas of Amplitude-Integrated EEGs in the Newborn. 3rd ed. CRC Press; 2025.

7. Chalak LF, Nguyen KA, Prempunpong C, et al. Prospective research in infants with mild encephalopathy identified in the first six hours of life: neurodevelopmental outcomes at 18-22 months. Pediatr Res. 2018;84(6):861–868.

8. Finder M, Boylan GB, Twomey D, Ahearne C, Murray DM, Hallberg B. Two-year neurodevelopmental outcomes after mild hypoxic ischemic encephalopathy in the era of therapeutic hypothermia. JAMA Pediatr. 2020;174(1):48–55.

9. Chalak LF, Slaughter JL, King WC, Sepulveda P, Wisniewski SR. A new horizon for understanding the comparative effectiveness for cooling prospectively infants with mild encephalopathy. Clin Perinatol. 2024;51(3):605–616.

10. Garegrat R, Montaldo P, Burgod C, et al. Whole-body hypothermia in mild neonatal encephalopathy: protocol for a multicentre phase III randomised controlled trial. BMC Pediatr. 2024;24(1):460.

11. Chalak L. New horizons in mild hypoxic-ischemic encephalopathy: a standardized algorithm to move past conundrum of care. Clin Perinatol. 2022;49(1):279–294.

12. Acun C, Sisman J, El-Dib M. Mild neonatal hypoxic-ischemic encephalopathy: current evidence and ongoing controversies. J Neonatal Perinatal Med. Published online August 7, 2026. doi:10.1177/19345798261475683

13. Hermans T, Dereymaeker A, Lemmens K, et al. Toward automated neonatal EEG analysis: multi-center validation of a reliable deep learning pipeline. Front Neurosci. 2026;20:1750045.

14. Moghadam SM, Airaksinen M, Nevalainen P, et al. An automated bedside measure for monitoring neonatal cortical activity: a supervised deep learning-based electroencephalogram classifier with external cohort validation. Lancet Digit Health. 2022;4(12):e884–e892.

15. Hogan R, Mathieson SR, Luca A, et al. Scaling convolutional neural networks achieves expert level seizure detection in neonatal EEG. NPJ Digit Med. 2025;8(1):17.

16. Stevenson NJ, Oberdorfer L, Tataranno ML, et al. Automated cot-side tracking of functional brain age in preterm infants. Ann Clin Transl Neurol. 2020;7(6):891–902.

17. Walsh BH, Murray DM, Boylan GB. The use of conventional EEG for the assessment of hypoxic ischaemic encephalopathy in the newborn: a review. Clin Neurophysiol. 2011;122(7):1284–1294.

18. Montazeri S, Gonzalez-Tamez K, Ågren J, Hellström-Westas L, Vanhatalo S. Clinical validation of the new EEG trend, Brain State of the Newborn, against aEEG interpretation. Acta Paediatr. Published online November 3, 2026. doi:10.1111/apa.70811

19. Montazeri S, Nevalainen P, Metsäranta M, Stevenson NJ, Vanhatalo S. Clinical outcome prediction with an automated EEG trend, Brain State of the Newborn, after perinatal asphyxia. Clin Neurophysiol. 2024;162:68–76.

20. Kota S, Kang S, Liu YL, et al. Prognostic value of quantitative EEG in early hours of life for neonatal encephalopathy and neurodevelopmental outcomes. Pediatr Res. 2024;96(3):685–694.

21. Dilena R, Cilio MR. Free access via computational cloud to deep learning-based EEG assessment in neonatal hypoxic-ischemic encephalopathy: revolutionary opportunities to overcome health disparities. Pediatr Res. 2024;96(4):841–843.

22. Rondagh M, Schrama WJJ, de Vries LS, et al. Brain State of the Newborn as a biomarker for brain injury in infants with hypoxic-ischemic encephalopathy. J Pediatr. 2025;285:114702.

23. O’Toole JM, Mathieson SR, Raurale SA, et al. Neonatal EEG graded for severity of background abnormalities in hypoxic-ischaemic encephalopathy. Sci Data. 2023;10(1):129.

24. Wang X, Liu H, Kota S, et al. EEG phase-amplitude coupling to stratify encephalopathy severity in the developing brain. Comput Methods Programs Biomed. 2022;214:106593.

25. Tuiskula A, Pospelov AS, Nevalainen P, et al. Quantitative EEG features during the first day correlate to clinical outcome in perinatal asphyxia. Pediatr Res. 2025;97(1):261–267.

26. Sabir H. Neuroprotective therapies for neonatal hypoxic-ischemic brain injury: a contemporary update. Semin Perinatol. 2025;49(8):152128.

27. Sabir H, Bonifacio SL, Gunn AJ, et al. Unanswered questions regarding therapeutic hypothermia for neonates with neonatal encephalopathy. Semin Fetal Neonatal Med. 2021;26(5):101257.

28. Chalak L, Latremouille S, Mir I, Sanchez PJ, Sant’Anna G. A review of the conundrum of mild hypoxic-ischemic encephalopathy: current challenges and moving forward. Early Hum Dev. 2018;120:88–94.

29. Cornet MC, Numis AL, Wusthoff CJ, et al. Automated EEG background analysis and 2-year outcomes in neonatal hypoxic-ischemic encephalopathy. JAMA Netw Open. 2025;8(12):e2548321.

30. Hurley T, Quirke F, Branagan A, et al. Systematic review of terminology, definitions, and eligibility criteria in trials of neonatal encephalopathy, hypoxic-ischemic encephalopathy, and perinatal asphyxia. Pediatr Res. 2026;100(2):696–713.

