## Supplementary materials for "Automated Electroencephalography-Based Score of Neonatal Encephalopathy Severity"



**eTable 1.** Characteristics of the EEG Datasets Used for Development and External Validation of the ENES Algorithm

**eFigure 1.** ENES Classifier Architecture and Derivation of the Continuous ENES Output

**eMethods.** Datasets, MRI and Clinical Outcomes, Model Training, aEEG Computation, and Statistical Analyses

**eFigure 2.** ENES, BSN, and aEEG Values by Clinical Outcome.

**eTable 2.** Agreement With the Clinical NE Grade by EEG Epoch Length

**eResults.** Mixed-Effects Models, External Validation by Dataset, and Additional Comparisons

**eFigure 3.** External Validation of ENES in the Helsinki Dataset

**eFigure 4.** External Validation of ENES in the Dallas Dataset

**eFigure 5.** External Validation of ENES in the Bristol Dataset

**eTable 3.** Separation of NE Grades by ENES, BSN, and aEEG in the Pooled Validation Cohorts

**eFigure 6.** Development of NE Grade Separation Over the First Postnatal Day

**eFigure 7.** Mixed-Effects Analysis of NE Grade Separation in the Validation Datasets

**eFigure 8.** Mixed-Effects Pairwise Differences Between MRI Scores and Between Clinical Outcome Groups

**eFigure 9.** Overlap Between MRI Score Distributions in Moderate vs Severe NE

**eTable 4.** Pairwise Comparisons of Correlations Between EEG-Derived Measures and MRI Scores

**eTable 5.** Omnibus Kruskal-Wallis Tests Across Clinical Outcome Groups

**eTable 6.** Pairwise Contrasts Between Clinical Outcome Groups at 10-12 Hours PNA

**eTable 7.** Pairwise Contrasts Between Clinical Outcome Groups at 22-24 Hours PNA

**eReferences**



This supplementary material has been provided by the authors to give readers additional information about their work.

### eTable 1. Characteristics of the EEG Datasets Used for Development and External Validation of the ENES Algorithm

| | Development: Helsinki | Validation 1: Helsinki | Validation 2: Dallas | Validation 3: Bristol |
| --- | --- | --- | --- | --- |
| Time of collection | 2016-2020 | 2011-2023 | 2018-2019 | 2020-2025 |
| Infants (recordings), No. | 94 (105) | 101 (135) | 42 (42) | 79 (79) |
| PA; NE1; NE2; NE3, No. | 18; 10; 54; 12 | 1; 25; 48; 27 | 0; 19; 21; 2 | 34; 31; 14[a] |
| Female, No. (%) | 45 (48) | 49 (48.5) | 15 (36) | 38 (48) |
| Device; sampling rate | NicoletOne EEG (Cardinal Healthcare, USA); 250 Hz | NicoletOne EEG (Cardinal Healthcare, USA); 250 Hz | Nihon Kohden (Japan); 256 Hz | Olympic Brainz CFM Neonatal Monitor (Natus, USA); 250 Hz |
| Recording duration, median (IQR), h | 20.9 (19.6-21.7) | 22.0 (21.0-23.0) | 49.9 (24.41-88.05) | 8 (6.38-12.73) |
| Total, h | 1906 | 2008 | 2392 | 1245 |

Abbreviations: NE1, mild neonatal encephalopathy; NE2, moderate; NE3, severe; PA, perinatal asphyxia without neonatal encephalopathy.

[a]Moderate and severe were combined in this cohort.

### eFigure 1. ENES Classifier Architecture and Derivation of the Continuous ENES Output

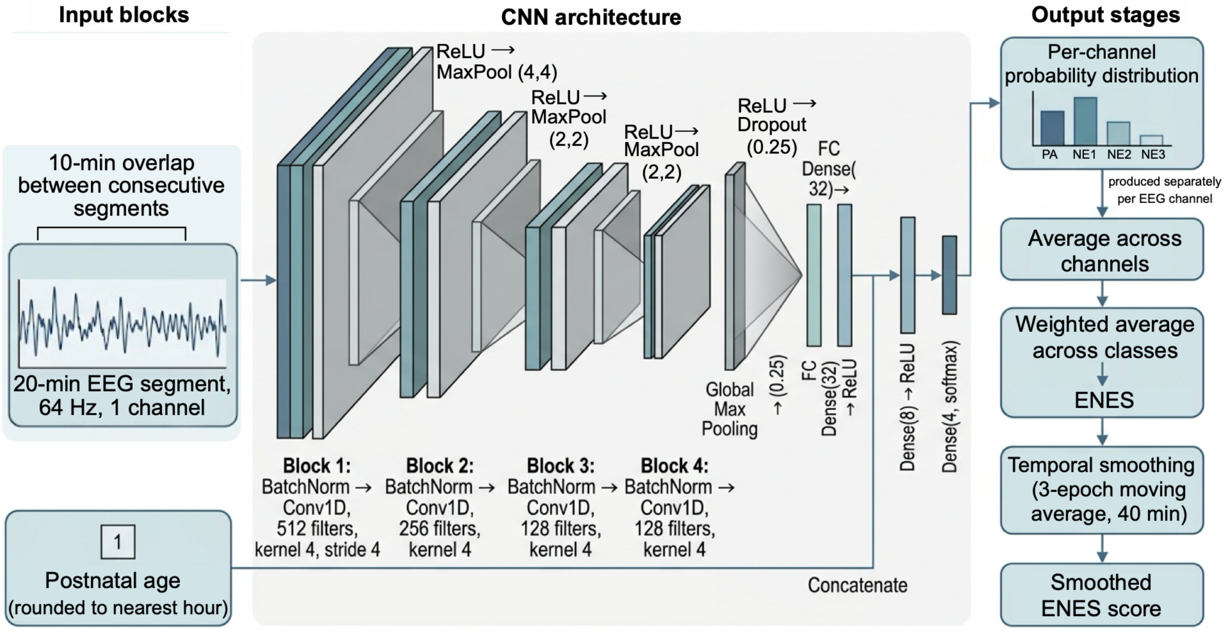



The convolutional neural network takes a 20-minute single-channel EEG segment (64 Hz) and the infant’s postnatal age as input and outputs a probability distribution over 4 NE severity grades, computed separately for each EEG channel (architecture adapted from [Montazeri et al, 2022]). Per-channel probabilities are averaged across channels, converted into a continuous ENES score by weighted averaging across classes, and temporally smoothed using a 3-epoch (40-minute) moving-average filter. ENES indicates EEG-based Neonatal Encephalopathy Score; NE, neonatal encephalopathy; PA, perinatal asphyxia without NE.

### eMethods. Datasets, MRI and Clinical Outcomes, Model Training, aEEG Computation, and Statistical Analyses

#### Validation Datasets

eTable 1 gives a comparative summary. The first validation dataset comprised 101 term newborn infants with perinatal asphyxia treated at Helsinki University Hospital. They were pooled from 3 prospectively collected, population-based cohorts.[1,2] MRI and neurodevelopmental outcome data were available for 80 infants (see MRI and Clinical Outcomes). The second validation dataset comprised 42 term newborn infants with mild to severe NE admitted to Parkland Hospital during 2018-2019. Nineteen newborns with mild NE did not receive therapeutic hypothermia (TH), and 23 with moderate or severe NE received TH within 6 hours of life. The third validation dataset comprised 79 term-born infants with and without encephalopathy secondary to perinatal asphyxia, admitted to the neonatal intensive care unit at St Michael’s Hospital, Bristol, United Kingdom. All infants with moderate and severe NE were treated with TH.

#### MRI and Clinical Outcomes

The cohort from which these infants were collated has been described previously.[3] MRI was scored into 6 categories: 0, normal; 1A, minimal lesions; 1B, more extensive lesions without basal ganglia, thalamus, internal capsule, or watershed involvement; 2A, involvement of basal ganglia, thalamus, internal capsule, or watershed region without additional lesions; 2B, 2A plus additional lesions; and 3, cerebral hemispheric devastation. Clinical outcomes were classified as normal, cerebral palsy (CP), CP with epilepsy, or death, and were similarly correlated with model outputs to assess prognostic utility. The infants pooled in these analyses were originally assigned to either the development dataset ($n = 45$) or the validation dataset ($n = 35$). For a full separation between training and testing, the ENES values of infants in the development dataset were taken from the leave-one-subject-out cross-validation in which the given infant was excluded from model training; infants in the validation dataset were analyzed with the final ENES model. In this setting, pooling across datasets cannot inflate findings by leaking information because ENES was not trained on these outcomes, and NE prediction is not tested here.

#### Training Details and Architecture of the ENES Model

The ENES model was trained with categorical cross-entropy and the Adam optimizer (learning rate $10^{-3}$, batch size 16), with early stopping on the validation loss (maximum 500 passes), a 10-fold learning-rate reduction after 10 passes without improvement, and the best-validation weights retained. Class imbalance was handled at the data level (replication, polarity inversion and time reversal of minority grades, and subsampling) rather than by loss weighting. In leave-one-subject-out cross-validation, the held-out infant was never used for training, early stopping, or checkpoint selection; architecture and settings were fixed a priori from our previous work and identical in all folds (eFigure 2). The final model was trained with the same procedure on the development infants with a clinical grade and applied unchanged to the external cohorts. The implementation was in Python using Keras with a TensorFlow backend and trained on a GeForce GTX 1070 graphics processing unit.

The 20-minute epoch length was chosen empirically (eTable 2) to capture the minute-scale background features used in clinical grading while keeping hourly resolution, and was confirmed by retraining the network with 1- to 40-minute inputs under identical conditions: 20 minutes gave the highest agreement with the clinical grade at all 3 ages, shorter epochs were consistently but modestly lower, and 40-minute epochs were clearly lower (eTable 2).

#### Statistical Analyses

For each measure, values were $z$ scored and oriented so that higher values indicate more severe findings. In the window model, per-infant window medians were modeled with fixed effects for each grade-by-window combination (and cohort in the pooled validation data, or ENES source in the MRI and outcome analyses). Grade effects within each window were tested with $F$ tests, and pairwise contrasts were reported as standardized differences $d$ (difference divided by the model-estimated total SD; Satterthwaite degrees of freedom; Holm correction within measure and window). Variance attributable to grade was estimated as the difference in marginal $R^2$[4] between models with and without grade. Temporal stability was tested with likelihood-ratio tests of the grade × window interaction and, in hourly models (hours 1-24; grade, linear and quadratic time, and their interactions; random intercept and slope per infant), of the grade × time interaction. To compare measures, ENES and each benchmark measure (BSN, aEEG lower margin, and aEEG median) were modeled jointly (random intercepts per infant and per infant-measure), and the difference in grade separation between measures was tested for each pair of grades and window (Holm corrected).

For every pair, we additionally report the rank-biserial correlation $r_{rb}$, derived from the Mann-Whitney $U$ as $(U_1 - U_2)/(n_1 \cdot n_2)$, together with its 95% CI obtained via Fisher $z$ transformation. It is bounded in $[-1, 1]$ and is the difference between the probability that a randomly chosen patient from one group has a higher ENES than a randomly chosen patient from the other group and the reverse probability; for example, 0.40 indicates a 70% vs 30% stochastic dominance of the higher-ranked group.

Conventional magnitude thresholds ($|r_{rb}|$ of about 0.10, small; 0.30, medium; and 0.50, large) are used to assess the practical meaning of each contrast independently of the $P$ value. The small-sample–corrected Cohen $d$ (Hedges $g$) is reported alongside $r_{rb}$ to facilitate comparison with parametric literature, with the same directional sign convention. In the figures, the Kruskal-Wallis $\varepsilon^2$ with significance stars is shown above each panel, and pairwise contrasts are shown in separate panels as effect sizes with 95% CIs (filled markers: Holm-corrected $P < .05$). Groups with fewer than 2 infants in a window were displayed but not tested; negative $\varepsilon^2$ values are shown as 0.

### eFigure 2. ENES, BSN, and aEEG Values by Clinical Outcome.

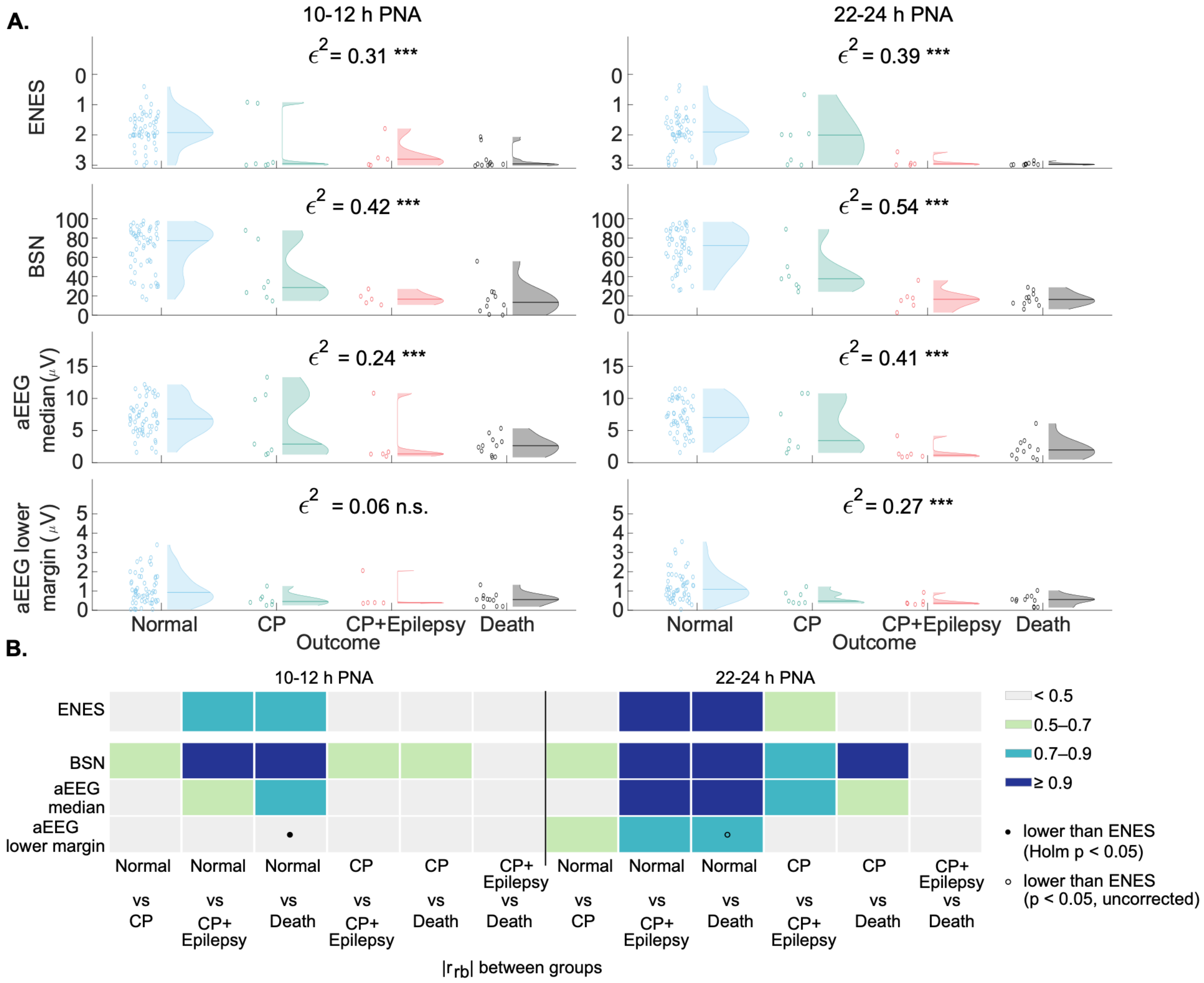


A, Per-infant values by outcome group in 2 postnatal time windows, with Kruskal-Wallis $\varepsilon^2$ above each panel. B, Pairwise effect sizes ($|r_{rb}|$) between outcome groups, shown as color bands; filled circles indicate lower than ENES at Holm-corrected $P < .05$, and open circles, lower than ENES at uncorrected $P < .05$. aEEG indicates amplitude-integrated EEG; BSN, Brain State of the Newborn; CP, cerebral palsy; ENES, EEG-based Neonatal Encephalopathy Score; PNA, postnatal age.

### eTable 2. Agreement With the Clinical NE Grade by EEG Epoch Length

| Epoch length, min | 6 h | 12 h | 24 h |
| --- | --- | --- | --- |
| 1 | 0.49 | 0.46 | 0.48 |
| 10 | 0.58 | 0.52 | 0.50 |
| 15 | 0.54 | 0.50 | 0.52 |
| 20 | **0.62** | **0.55** | **0.55** |
| 40 | 0.30 | 0.34 | 0.41 |

Values are quadratic-weighted $\kappa$ from 5-fold subject-wise cross-validation ($n = 94$). Bold indicates the epoch length used.

### eResults. Mixed-Effects Models, External Validation by Dataset, and Additional Comparisons

#### Mixed-Effects Models

Because infants contributed longitudinal EEG data and therefore repeated measures, we used linear mixed-effects models to account for the dependence between time windows (eFigure 7). In the pooled validation data adjusted for dataset, NE grade differentiation was significant in all time windows and for all EEG measures ($P \leq .02$) (eFigure 7B), and it did not change significantly across windows for any measure (grade × window, all $P \geq .53$). Hourly models showed modest time dependence of the grade differences for all measures (grade × time, $P < .001$ to $P = .04$) (eFigure 7B). However, the effect sizes varied: NE grade explained a similar proportion of variance in ENES and BSN (marginal $R^2$, 0.41 and 0.40) and clearly less in aEEG median (0.19) and aEEG lower margin (0.07) (eFigure 7A).

ENES differentiated NE1 from NE2 in all time windows, showing large standardized differences ($d = 1.90$, 1.62, and 1.84), which were clearly larger than those with BSN (0.82, 0.67, and 0.65), aEEG median (0.58, 0.46, and 0.52), or aEEG lower margin (0.49, 0.41, and 0.28; not significant) (eFigure 7C). A within-infant comparison indicated that NE1 vs NE2 differentiation was significantly larger in every time window for ENES than for BSN (difference, 0.51, 0.51, and 0.78 SD; all Holm-corrected $P \leq .005$) or either aEEG feature (0.59 to 1.04 SD; all $P < .03$) (eFigure 7D). Conversely, BSN differentiated NE2 from NE3 more strongly than ENES ($d$ = 1.93-2.05 vs 0.82-1.00; difference, −0.47 to −0.66 SD; all $P < .03$) (eFigure 7C and D). ENES-based differentiation between NE1 and NE2 was stronger in both external validation datasets that included these grades (Helsinki, $d$ = 0.48-0.55 vs BSN −0.03 to −0.02 [not significant]; Dallas, $d$ = 4.0-4.3 vs BSN 0.56-0.93 [not significant]). None of the EEG measures differentiated PA from NE1 ($d$ = −0.72 to −1.22 at 4-6 hours

#### External Validation by Dataset

In the Helsinki dataset (eFigure 3), ENES showed stable and well-separated group trajectories across the full 24 hours of recording. Mild NE remained near ENES 0 to 0.5, whereas moderate NE clustered consistently around ENES 2, with a narrow IQR that remained stable from the earliest recordings through 24 hours PNA. The severe NE group maintained median ENES scores close to 3 throughout, with very little individual variability, particularly beyond 6 hours PNA. Grade separation was large in all windows ($\varepsilon^2$ = 0.52, 0.60, and 0.60), with significant contrasts between mild and moderate ($|r_{rb}|$ = 0.70-0.77) and between moderate and severe NE ($|r_{rb}|$ = 0.67-0.84).

In the Dallas dataset (eFigure 4), ENES trajectories showed a dynamic early pattern. The mild NE group started with ENES scores around 0 to 0.5 in the first hours and remained near 0 throughout the 24-hour recording, with a narrow IQR from the start. The moderate NE group started near ENES 1 and showed a progressive increase toward ENES 2 by 10-12 hours, where it stabilized for the remainder of the recording. In the severe NE group, only 1 infant was visible in the earliest time window, with ENES near 3, consistent with the limited number in this category; by 22-24 hours, the severe group clustered near ENES 2.5 to 3. The 3 groups were most clearly separated at 10-12 and 22-24 hours, with the mild group remaining at ENES less than 1 while the moderate and severe groups occupied higher ranges. BSN and aEEG did not differ significantly between grades in any window (ENES variance explained, 0.80 vs BSN, 0.26 and aEEG, approximately 0).

In the Bristol dataset (eFigure 5), ENES trajectories showed clear grouping by NE severity, spanning PA to moderate-severe NE. The PA group started near ENES 0 and remained at ENES less than 0.5 for most infants, with an early wide and later narrowing variance (IQR). The mild NE group showed ENES values near 0.5 to 1.0, with a larger spread until about 10 hours of age, settling at about ENES 1 by 22-24 hours of age. Infants with moderate-severe NE started near ENES 3, persisted at high levels, and were clearly separated from both PA and mild NE ($|r_{rb}|$ = 0.98-1.00 at 4-6 hours and 0.96 at 10-12 hours). The PA and mild NE distributions overlapped at 4-6 hours ($|r_{rb}|$ = 0.18; not significant). Because PA recordings ended before 10-12 hours, later windows mainly contain moderate-severe infants.

#### Pairwise Comparisons Across Time Windows

eTable 3 gives the omnibus Kruskal-Wallis effect size ($\varepsilon^2$) and all pairwise contrasts between NE grades for the pooled validation cohorts. Because only 1 infant with PA was monitored beyond 10 hours of age, PA was compared at 4-6 hours only. ENES showed the largest omnibus effect size in every window, and it separated mild from moderate NE better than the other measures, with a contrast that increased over time ($|r_{\mathrm{rb}}|$, 0.70, 0.73, and 0.84), whereas that of BSN decreased (0.65, 0.47, and 0.40). Moderate and severe NE were separated similarly by ENES and BSN. No measure separated PA from mild NE. The development of effect sizes over time is shown in eFigure 6.

#### MRI Injury and Clinical Outcomes

Because NE severity is directly linked to MRI findings, we first assessed how much of the MRI findings is not already predicted by NE severity. Most MRI scores were, as expected, lower (0-2A) with NE2 and higher (2B-3) with NE3; however, there was also a substantial (30.5%) overlap between the 2 distributions (eFigure 9), which provides an opportunity for additive EEG-based prediction. Mixed-effects pairwise differences are shown in eFigure 8, comparisons of correlations with MRI scores in eTable 4, and the full pairwise breakdown across clinical outcome groups in eTables 5 to 7.

### eFigure 3. External Validation of ENES in the Helsinki Dataset

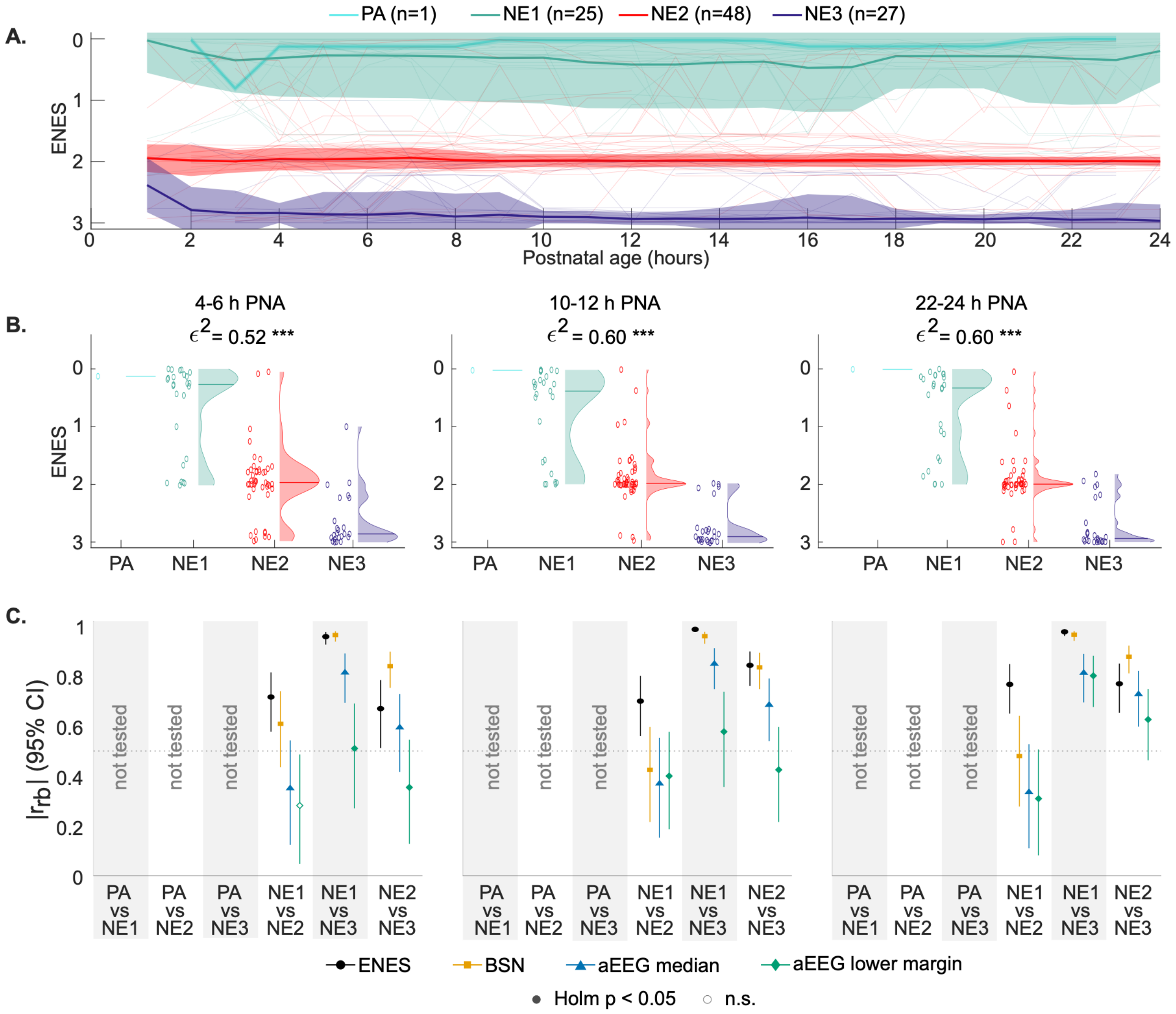



A, ENES trends for individual infants for the first 24 hours of life with group median and IQR. B, Per-infant median ENES by NE category at 3 postnatal ages, with Kruskal-Wallis $\varepsilon^2$. C, Pairwise effect sizes for ENES, BSN, and aEEG measures ($|r_{rb}|$ with 95% CI; filled markers, Holm-corrected $P < .05$). Light blue indicates PA (n = 1, not tested); green, mild NE; red, moderate NE; and purple, severe NE. aEEG indicates amplitude-integrated EEG; BSN, Brain State of the Newborn; ENES, EEG-based Neonatal Encephalopathy Score; NE, neonatal encephalopathy; PA, perinatal asphyxia without NE; PNA, postnatal age.

### eFigure 4. External Validation of ENES in the Dallas Dataset

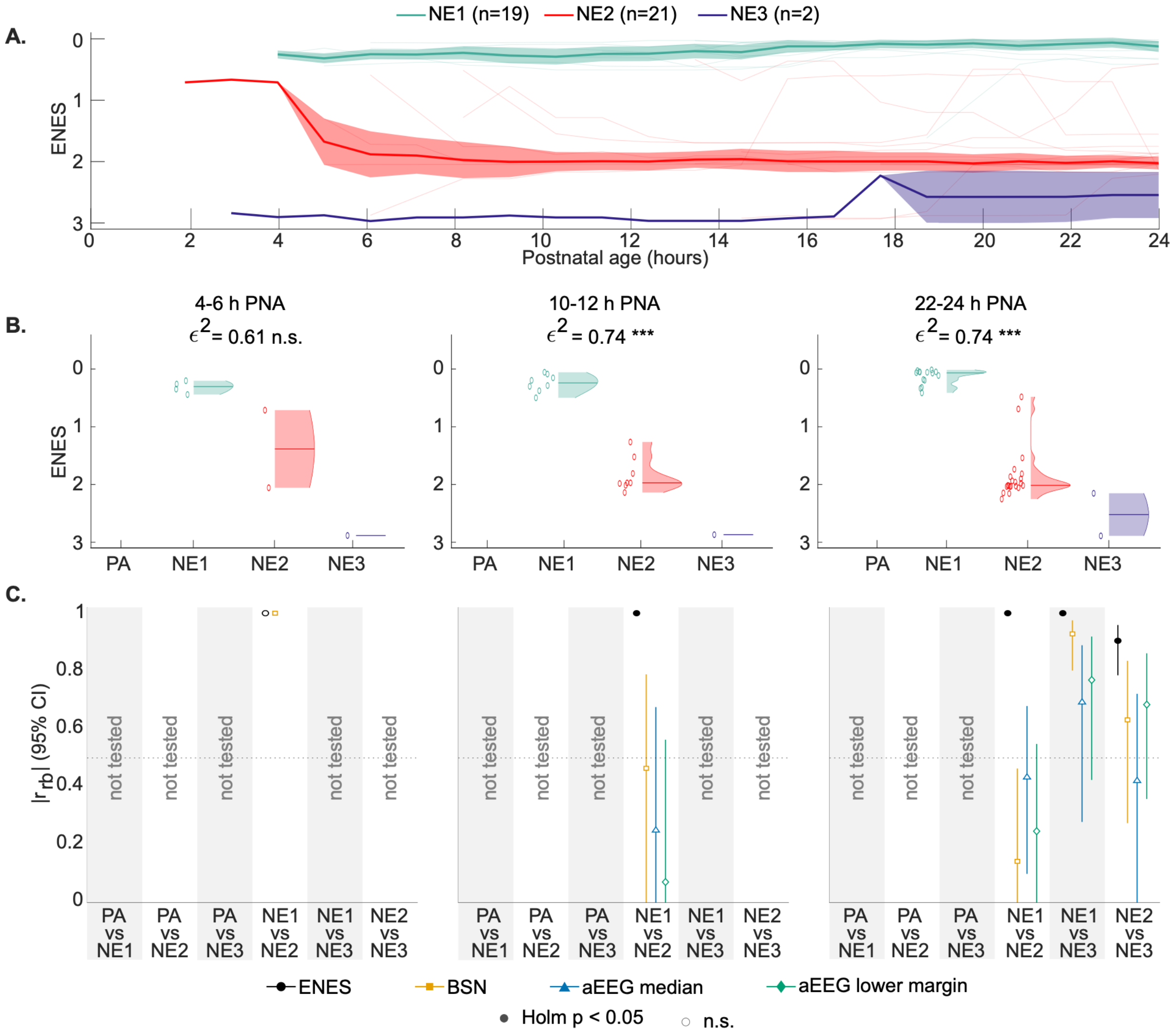



A, ENES trends for individual infants for the first 24 hours of life with group median and IQR. B, Per-infant median ENES by NE category at 3 postnatal ages, with Kruskal-Wallis $\varepsilon^2$. C, Pairwise effect sizes for ENES, BSN, and aEEG measures ($|r_{rb}|$ with 95% CI; filled markers, Holm-corrected $P < .05$). Green indicates mild NE; red, moderate NE; and purple, severe NE. aEEG indicates amplitude-integrated EEG; BSN, Brain State of the Newborn; ENES, EEG-based Neonatal Encephalopathy Score; NE, neonatal encephalopathy; PA, perinatal asphyxia without NE; PNA, postnatal age.

### eFigure 5. External Validation of ENES in the Bristol Dataset

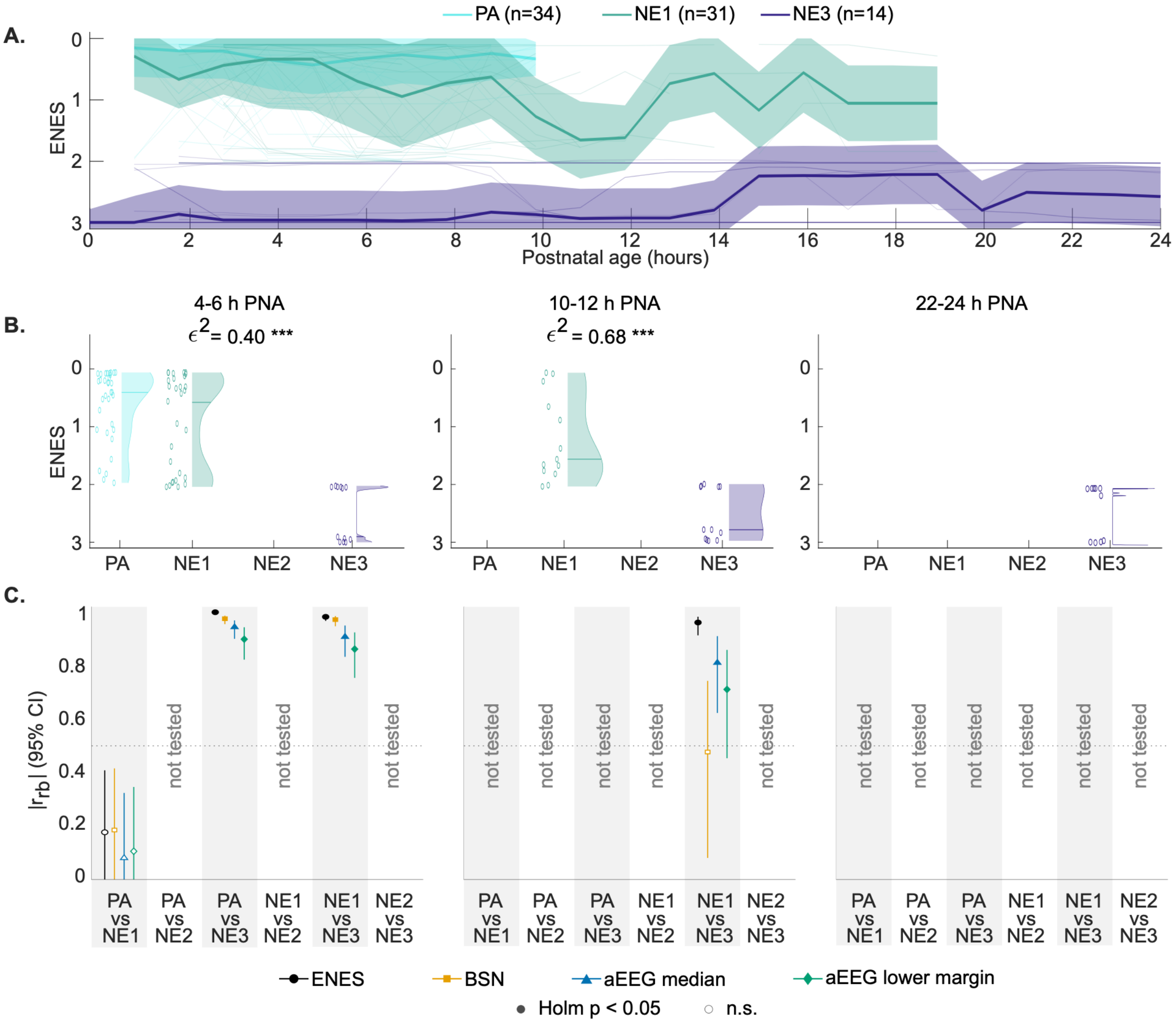


A, ENES trends for individual infants for the first 24 hours of life with group median and IQR. B, Per-infant median ENES by NE category at 3 postnatal ages, with Kruskal-Wallis $\varepsilon^2$. C, Pairwise effect sizes for ENES, BSN, and aEEG measures ($|r_{rb}|$ with 95% CI; filled markers, Holm-corrected $P < .05$). Light blue indicates PA; green, mild NE; and purple, moderate or severe NE combined (labeled HIE III). No infants were labeled HIE II in this dataset. aEEG indicates amplitude-integrated EEG; BSN, Brain State of the Newborn; ENES, EEG-based Neonatal Encephalopathy Score; NE, neonatal encephalopathy; PA, perinatal asphyxia without NE; PNA, postnatal age.

### eTable 3. Separation of NE Grades by ENES, BSN, and aEEG in the Pooled Validation Cohorts

| Comparison | ENES | BSN | aEEG median | aEEG lower margin |
| --- | --- | --- | --- | --- |
| **4-6 h PNA (n = 174)** | | | | |
| Omnibus (Kruskal-Wallis $\varepsilon^2$) | **0.60**[c] | 0.59[c] | 0.36[c] | 0.26[c] |
| PA vs NE1 | 0.14[b] | 0.24[b] | 0.16[b] | 0.00[b] |
| PA vs NE2 | **0.86**[c] | 0.77[c] | 0.53[c] | 0.50[c] |
| PA vs NE3 | **0.99**[c] | **0.99**[c] | 0.86[c] | 0.77[c] |
| NE1 vs NE2 | **0.70**[c] | 0.65[c] | 0.42[c] | 0.42[c] |
| NE1 vs NE3 | 0.96[c] | **0.97**[c] | 0.81[c] | 0.67[c] |
| NE2 vs NE3 | 0.62[c] | **0.77**[c] | 0.53[c] | 0.35[e] |
| **10-12 h PNA (n = 136-141)** | | | | |
| Omnibus (Kruskal-Wallis $\varepsilon^2$) | **0.62**[c] | 0.37[c] | 0.34[c] | 0.21[c] |
| NE1 vs NE2 | **0.73**[c] | 0.47[c] | 0.43[c] | 0.45[c] |
| NE1 vs NE3 | **0.98**[c] | 0.81[c] | 0.80[c] | 0.63[c] |
| NE2 vs NE3 | **0.76**[c] | 0.65[c] | 0.58[c] | 0.34[d] |
| **22-24 h PNA (n = 142-145)** | | | | |
| Omnibus (Kruskal-Wallis $\varepsilon^2$) | **0.62**[c] | 0.42[c] | 0.30[c] | 0.24[c] |
| NE1 vs NE2 | **0.84**[c] | 0.40[c] | 0.38[d] | 0.27[e] |
| NE1 vs NE3 | **0.98**[c] | 0.90[c] | 0.75[c] | 0.72[c] |
| NE2 vs NE3 | 0.71[c] | **0.72**[c] | 0.59[c] | 0.53[c] |

The omnibus rows give the Kruskal-Wallis effect size $\varepsilon^2$; the other rows give the absolute rank-biserial correlation $|r_{\mathrm{rb}}|$ (Wilcoxon rank-sum, Holm corrected within window and measure). Bold marks the largest significant effect size in each row.[a]

Abbreviations: aEEG, amplitude-integrated EEG; BSN, Brain State of the Newborn; ENES, EEG-based Neonatal Encephalopathy Score; NE1, mild neonatal encephalopathy; NE2, moderate; NE3, severe; PA, perinatal asphyxia without neonatal encephalopathy; PNA, postnatal age.

[a] $\varepsilon^2$ of at least 0.26 and $|r_{\mathrm{rb}}|$ of at least 0.50 are conventionally large effects.

[b] Not significant.

[c] $P < .001$.

[d] $P < .01$.

[e] $P < .05$.

### eFigure 6. Development of NE Grade Separation Over the First Postnatal Day

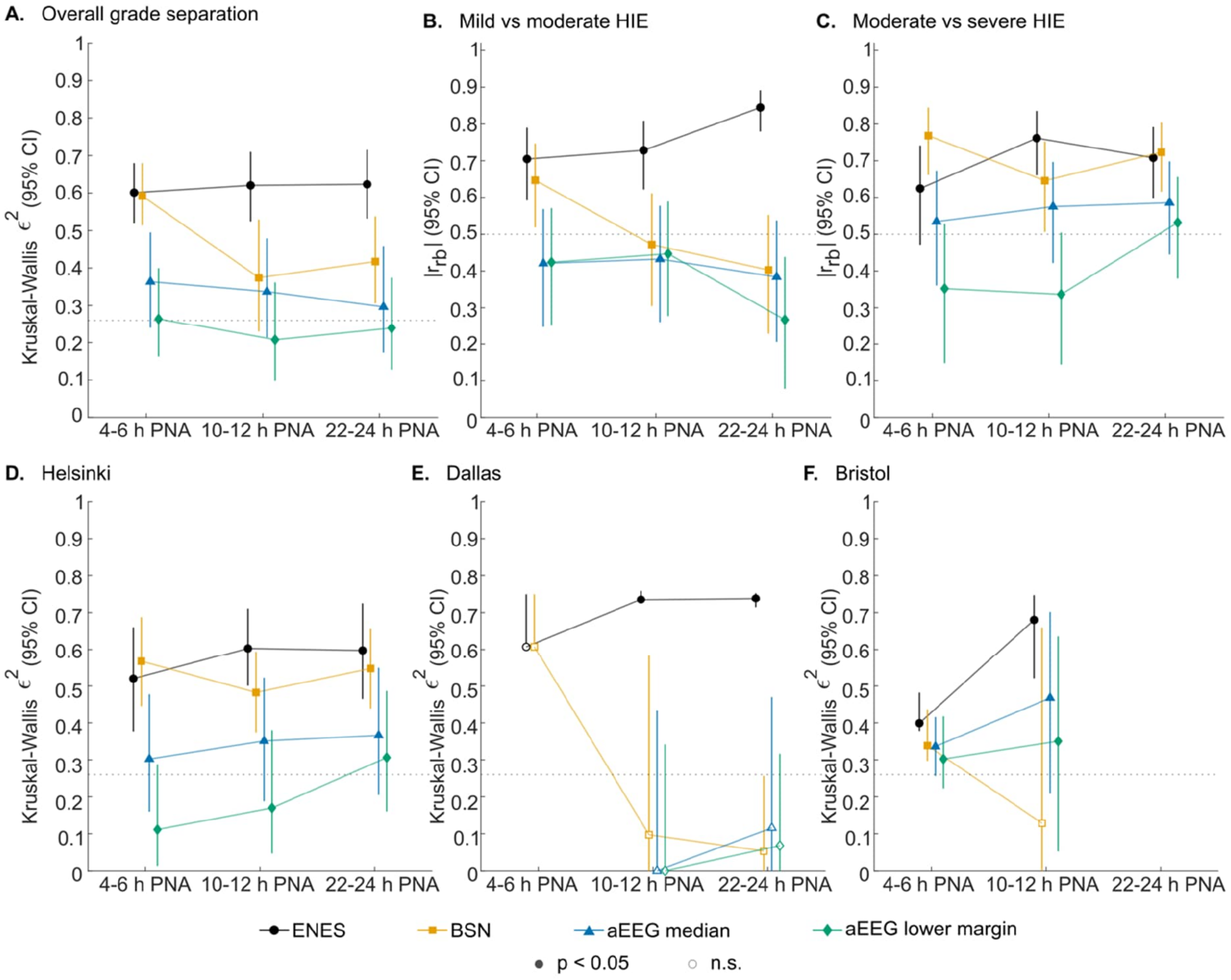


A, Kruskal-Wallis $\varepsilon^2$ per time window with bootstrap 95% CIs (2000 resamples of infants within each grade), all validation cohorts combined. B, Mild vs moderate NE, and C, moderate vs severe NE: rank-biserial $|r_{rb}|$ with 95% CI. D-F, Kruskal-Wallis $\varepsilon^2$ with bootstrap 95% CIs in the Helsinki (D), Dallas (E), and Bristol (F) cohorts. Black indicates ENES; orange, BSN; blue, aEEG median; and green, aEEG lower margin. Filled markers indicate statistical significance (Kruskal-Wallis $P < .05$ in A; Holm-corrected $P < .05$ in B and C); open markers, not significant. Dotted lines mark large effects ($\varepsilon^2 = 0.26$; $|r_{rb}| = 0.50$). aEEG indicates amplitude-integrated EEG; BSN, Brain State of the Newborn; ENES, EEG-based Neonatal Encephalopathy Score; NE, neonatal encephalopathy; PA, perinatal asphyxia without NE; PNA, postnatal age.

### eFigure 7. Mixed-Effects Analysis of NE Grade Separation in the Validation Datasets

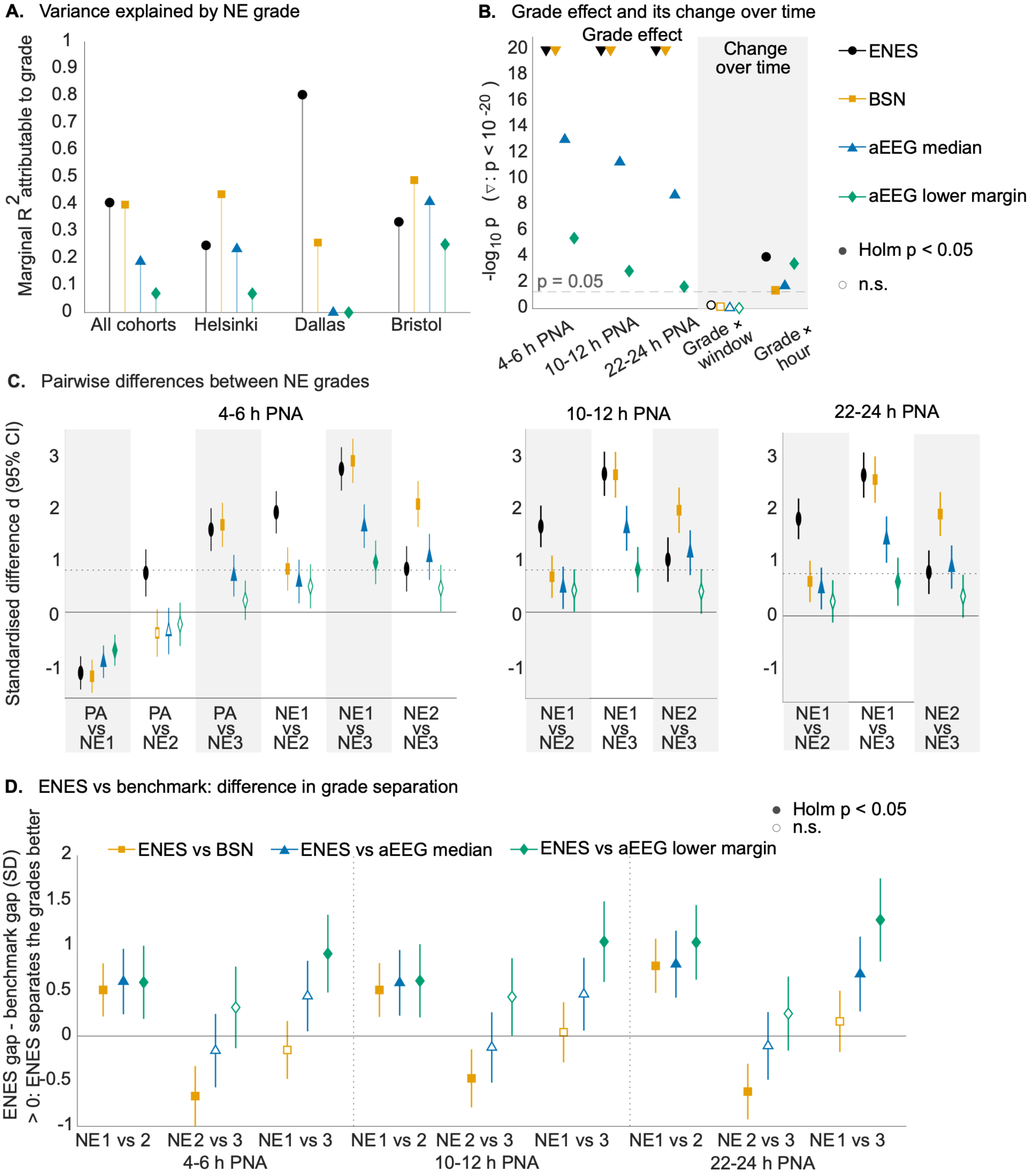



A, Variance attributable to NE severity (difference in marginal $R^2$) in all cohorts (cohort adjusted) and in each cohort. B, Significance ($-\log_{10} P$) of the grade effect in each postnatal window and of its change over time: grade × window (window medians, NE1-NE3) and grade × hour (hourly values, hours 1-24). Dashed line, $P = .05$; triangle, $P < 10^{-20}$. C, Pairwise standardized differences $d$ (95% CI) between grades in each window. The dotted line marks $d = 0.8$ (large effect). D, Difference in grade separation between ENES and each benchmark within the same infants (ENES gap minus benchmark gap, in SD units, 95%

CI). Values above 0 mean ENES separates the grades better. Black indicates ENES; orange, BSN; blue, aEEG median; and green, aEEG lower margin. Filled markers indicate $P < .05$ (Holm corrected in C and D); open markers, not significant. aEEG indicates amplitude-integrated EEG; BSN, Brain State of the Newborn; ENES, EEG-based Neonatal Encephalopathy Score; NE, neonatal encephalopathy; PA, perinatal asphyxia without NE; PNA, postnatal age.

### eFigure 8. Mixed-Effects Pairwise Differences Between MRI Scores and Between Clinical Outcome Groups

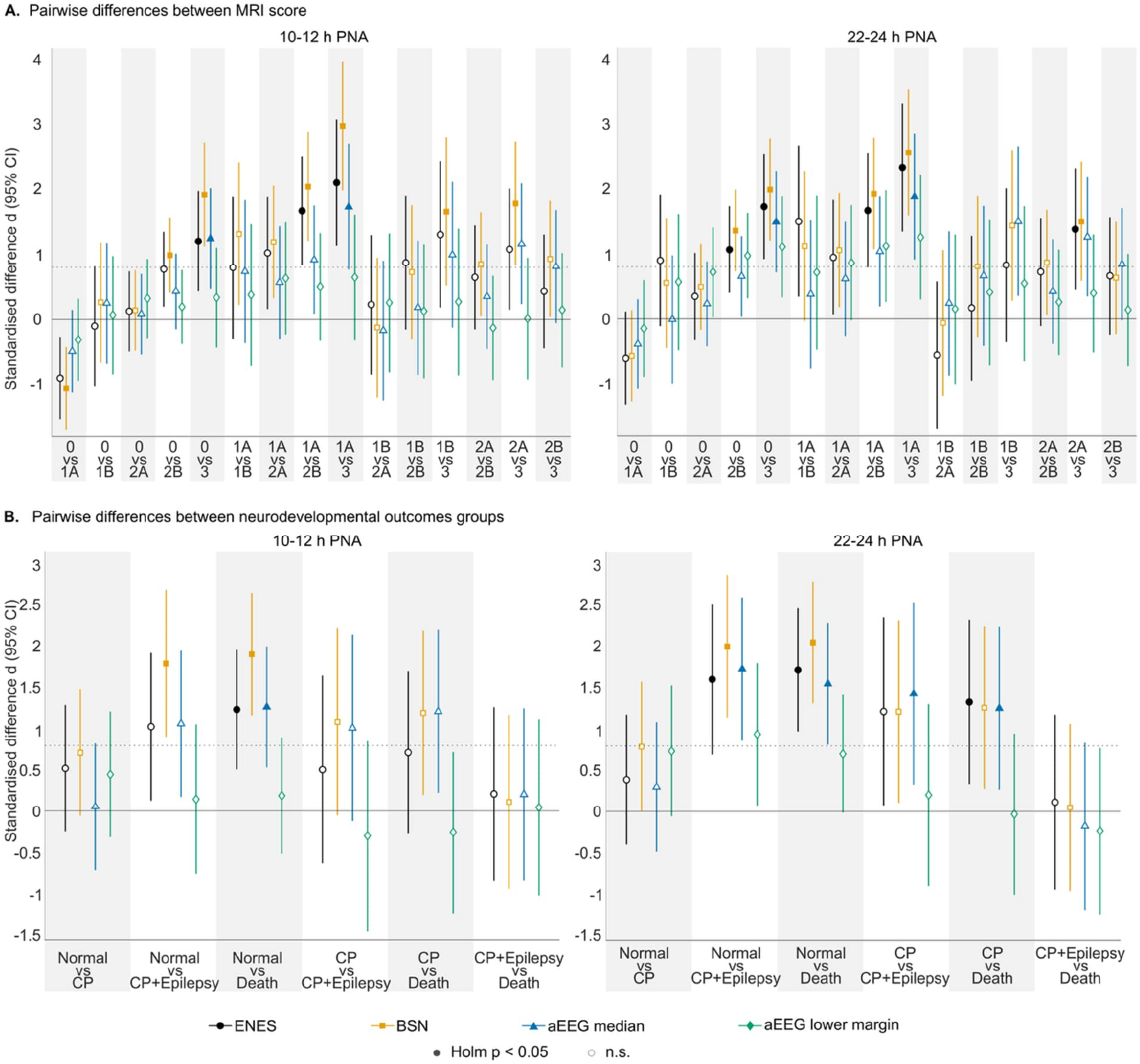


Standardized differences *d* (95% CI) between (A) MRI injury scores and (B) neurodevelopmental outcome groups for ENES, BSN, aEEG median, and aEEG lower margin at 10-12 and 22-24 hours PNA (ENES source included as covariate). Filled markers indicate Holm-corrected $P < .05$. aEEG indicates amplitude-integrated EEG; BSN, Brain State of the Newborn; CP, cerebral palsy; ENES, EEG-based Neonatal Encephalopathy Score; PNA, postnatal age.

### eFigure 9. Overlap Between MRI Score Distributions in Moderate vs Severe NE

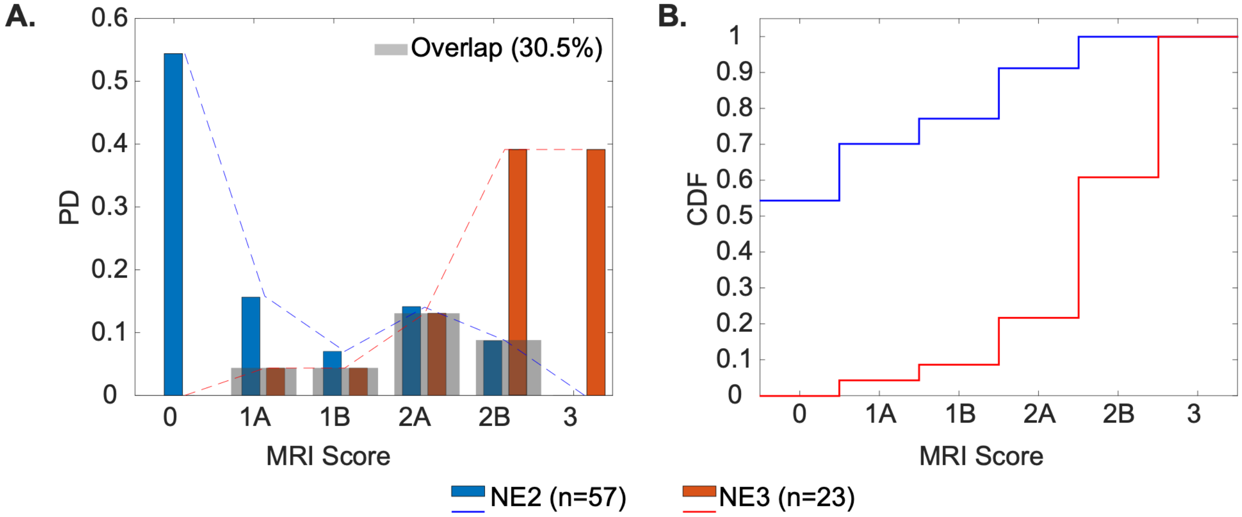


A, Probability distribution and B, cumulative distribution of MRI brain injury scores in infants with moderate NE (NE2, blue, n = 57) and severe NE (NE3, red, n = 23). The gray area marks the shared area of 30.5%. CDF indicates cumulative distribution function; NE, neonatal encephalopathy; PD, probability density.

#### eTable 4. Pairwise Comparisons of Correlations Between EEG-Derived Measures and MRI Scores

| Row vs column | vs BSN | vs aEEG median | vs aEEG lower margin |
| --- | --- | --- | --- |
| **10-12 h PNA** | | | |
| ENES | $z = -1.45$; $P = .15$ | $z = 1.01$; $P = .31$ | **$z = 2.11$; $P = .04$** |
| BSN | — | **$z = 2.57$; $P = .01$** | **$z = 3.29$; $P < .001$** |
| aEEG median | — | — | $z = 1.64$; $P = .10$ |
| **22-24 h PNA** | | | |
| ENES | $z = -1.67$; $P = .09$ | $z = 0.74$; $P = .46$ | $z = 0.41$; $P = .68$ |
| BSN | — | **$z = 3.13$; $P = .001$** | **$z = 2.39$; $P = .02$** |
| aEEG median | — | — | $z = -0.50$; $P = .62$ |

Pearson and Filon $z$ test (cocor), with 2-sided $P$ values. Positive $z$ indicates a stronger correlation for the row measure. Bold indicates a significant difference; in every such case the row measure had the stronger correlation. Abbreviations: aEEG, amplitude-integrated EEG; BSN, Brain State of the Newborn; ENES, EEG-based Neonatal Encephalopathy Score; PNA, postnatal age.

#### eTable 5. Omnibus Kruskal-Wallis Tests Across Clinical Outcome Groups

| Measure | $\varepsilon^2$, 10-12 h PNA | P value, 10-12 h | $\varepsilon^2$, 22-24 h PNA | P value, 22-24 h |
| --- | --- | --- | --- | --- |
| ENES | 0.306 | $<.001$ | 0.390 | $<.001$ |
| BSN | 0.419 | $<.001$ | 0.539 | $<.001$ |
| aEEG median | 0.243 | $<.001$ | 0.407 | $<.001$ |
| aEEG lower margin | 0.062 | .06[a] | 0.268 | $<.001$ |

Outcome groups: normal, cerebral palsy, cerebral palsy with epilepsy, and death. Abbreviations: aEEG, amplitude-integrated EEG; BSN, Brain State of the Newborn; ENES, EEG-based Neonatal Encephalopathy Score; PNA, postnatal age.

[a]Exact value, $P = .055$; not significant.

#### eTable 6. Pairwise Contrasts Between Clinical Outcome Groups at 10-12 Hours PNA

| Measure | Normal vs CP | Normal vs CP + epilepsy | Normal vs death | CP vs CP + epilepsy | CP vs death | CP + epilepsy vs death |
| --- | --- | --- | --- | --- | --- | --- |
| ENES | NS | NS | 0.89 (<.001) | NS | NS | NS |
| BSN | NS | 0.96 (.002) | 0.88 (<.001) | NS | NS | NS |
| aEEG median | NS | NS | 0.84 (<.001) | NS | NS | NS |
| aEEG lower margin | —[a] | —[a] | —[a] | —[a] | —[a] | —[a] |

Values are rank-biserial correlations (Holm-corrected *P* value). Abbreviations: aEEG, amplitude-integrated EEG; BSN, Brain State of the Newborn; CP, cerebral palsy; ENES, EEG-based Neonatal Encephalopathy Score; NS, not significant; PNA, postnatal age.

[a]Not tested because the omnibus Kruskal-Wallis test was not significant in this time window.

#### eTable 7. Pairwise Contrasts Between Clinical Outcome Groups at 22-24 Hours PNA

| Measure | Normal vs CP | Normal vs CP + epilepsy | Normal vs death | CP vs CP + epilepsy | CP vs death | CP + epilepsy vs death |
| --- | --- | --- | --- | --- | --- | --- |
| ENES | NS | 0.91 (.005) | 0.93 (<.001) | NS | NS | NS |
| BSN | 0.63 (.02) | 0.97 (<.001) | 0.99 (<.001) | 0.86 (.02) | 0.95 (.001) | NS |
| aEEG median | NS | 0.96 (<.001) | 0.90 (<.001) | NS | NS | NS |
| aEEG lower margin | NS | 0.76 (.01) | 0.69 (.002) | NS | NS | NS |

Values are rank-biserial correlations (Holm-corrected *P* value). Abbreviations: aEEG, amplitude-integrated EEG; BSN, Brain State of the Newborn; CP, cerebral palsy; ENES, EEG-based Neonatal Encephalopathy Score; NS, not significant; PNA, postnatal age.

### eReferences


1. Moghadam SM, Airaksinen M, Nevalainen P, et al. An automated bedside measure for monitoring neonatal cortical activity: a supervised deep learning-based electroencephalogram classifier with external cohort validation. *The Lancet Digital Health* 2022; 4(12): e884-e92.

2. Nyman J, Mikkonen K, Metsäranta M, et al. Poor aEEG background recovery after perinatal hypoxic ischemic encephalopathy predicts postneonatal epilepsy by age 4 years. *Clin Neurophysiol*. 2022;143:116-123.

3. Nevalainen P, Metsäranta M, Marchi V, Toiviainen-Salo S, Vanhatalo S, Lauronen L. Towards multimodal brain monitoring in asphyxiated newborns with amplitude-integrated EEG and simultaneous somatosensory evoked potentials. *Early Hum Dev*. 2021;153:105287.

4. Montazeri S, Nevalainen P, Metsäranta M, Stevenson NJ, Vanhatalo S. Clinical outcome prediction with an automated EEG trend, Brain State of the Newborn, after perinatal asphyxia. *Clin Neurophysiol*. 2024;162:68-76.

5. Nakagawa S, Schielzeth H. Repeatability for Gaussian and non-Gaussian data: a practical guide for biologists. *Biol Rev Camb Philos Soc*. 2010;85(4):935-956.
